# Biological foundation model variant-effect predictions add to genetic support for drug targets

**DOI:** 10.64898/2026.12.17.26370801

**Authors:** Noah Lorincz-Comi, Tina Keshavarzian, Varun Lodaya, Gaganjot Kaur, Nathan Lazar, Brendan Frey, Christopher B. Cole

## Abstract

Biological foundation models (BioFMs) predict the effect of genomic variants on molecular phenotypes, but their value for the discovery of genetically supported drug targets remains unclear. We extend gene-based testing (GBT) and Mendelian randomization (MR) frameworks to accommodate BioFM predictions, using a Monte Carlo approach to account for uncertainty, bias, and calibration in direction of effect. We apply this framework using FlashRNA to 19 polygenic traits in the UK Biobank and identify 708 tissue-specific gene-trait associations missed by both unweighted and GTEx v8 eQTL-weighted tests. A new variance-decomposition method allows for flexible identification of BioFM-QTLs, finding approximately 19-fold more genes with a valid instrument and 5-fold more significant MR associations than a comparable GTEx-based analysis. Both BioFM-MR and BioFM-GBT are significantly more enriched for approved drug targets than their GTEx counterparts, and increasing instrument count results in higher enrichment of DrugCentral annotations of specific drug-gene interactions. Across high-confidence gene-trait pairs with a clinical trial outcome, combined BioFM evidence remained predictive of trial success even after adjusting for established genetic support (OR = 5.1, *P* = 2 × 10*^−^*^3^), whereas the equivalent GTEx evidence did not (OR = 1.5, *P* = 0.28). We find that targets carrying both genetic support and BioFM evidence launched at 85% (11/13), double the rate of genetic support alone (14/34).

## 1 Background

Whether a therapeutic strategy is supported by observational human genetic data is an important consideration for gene target selection in complex disorders ^1^. However, generating and interpreting genetic evidence from large cohorts is a major challenge in the field, driven in part by difficulty interpreting the molecular effects of either common variants tagging an associated locus or rare variants aggregating within specific gene regions ^2^. Downstream of discovery, there exists a large experimental burden for prioritizing variants using either in vitro reporters or in vivo disease models, leading to both delays in translating findings to the clinic and challenges in prioritizing which results to validate ^3–7^. Recently, a new class of deep learning models has emerged as an in-silico surrogate for expensive experimental validation approaches. These models such as Enigma, Borzoi, AlphaGenome, and others (here collectively known as biological foundation models (BioFMs)), are trained on large corpora of functional genomic data (e.g. expression profiles from RNA-seq or CAGE-seq, epigenetic tracks from DNA-seq, ATAC-seq, ChIP-seq, spatial profiles from Hi-C or promoter-capture Hi-C) and aim to predict the impact of alterations to an individuals genome entirely in silico ^8–11^. Whereas conventional variant effect predictors typically output unsigned, context-agnostic scores of evolutionary conservation or human constraint (e.g., PhyloP ^12^, Gnocchi ^13^) or pathogenicity (e.g., REVEL ^14^, CADD ^15^), BioFMs generate signed, quantitative, cell-type- and tissue-specific predictions of how coding and non-coding variants alter molecular phenotypes across diverse functional genomics assays. While these models have recently increased massively in both scale and availability, there exists relatively limited evidence that their use within established frameworks can increase the power and precision of human genetic analyses ^16^.

One of the strongest forms of genetic support is an allelic series, in which naturally occurring loss- and gain-of-function (LoF and GoF respectively) variants imply different directions of phenotypic modulation ^17–19^. Allelic series establish a dose-response relationship between the degree of genetic perturbation and disease risk, and as such are robust to linkage. However, allelic series from rare LoF variants may require disease-enriched sequencing cohorts especially in constrained genes to increase power, while allelic series from common variant summary statistics require accurate annotation of pathogenicity and assumptions about the causality of individual variants. Mendelian Randomization (MR) extends the core intuition of an allelic series to perform causal inference of the effect of an exposure, such as alteration in gene expression, on a trait using naturally occurring genetic variants as instrumental variables. MR can be considered a specific form of an allelic series, in which the effect of the variant on the trait is measured using genome-wide association study (GWAS) associations, and the effect of a variant on a molecular phenotype is measured using quantitative trait loci (QTLs), e.g. ^20,21^. MR has been well established in the clinical literature as a tool for prioritizing drug targets for clinical trials such as Lp(a) and *IL6R* for coronary heart disease ^22,23^, *MTARC1* for liver cirrhosis ^24,25^, and *PCSK9* / *HMGCR* for cholesterol ^26^. MR can also be used to inform on clinical trials and side effects, such as identifying the myocardial infarction risk associated with SOST inhibitors ^27^ and the lack of efficacy of sPLA2-IIA for major vascular events ^28^. However, molecular QTLs and GWAS loci differ systematically. QTLs are enriched near promoters of weakly constrained genes, whereas trait-associated variants are enriched in constrained genes with complex regulatory architecture. As a result, many disease loci lack a colocalizing QTL instrument ^29,30^, limiting the applicability and the power of MR across phenotypes.

In contrast to traditional QTLs, BioFMs such as FlashRNA ^9^ provide many advantages for estimating which variants truly impact molecular phenotypes. Deep learning models of expression can estimate the effect of variants at any frequency (in contrast to traditional QTLs which require many copies of the variant to be observed for statistical power) and do not imply explicit biases based on array imputation or ascertainment bias in an eQTL cohort. They additionally predict the effect of a variant simultaneously on thousands of molecular phenotypes in different tissue or cell-type contexts, enabling massively high-throughput testing without the challenges of dataset aggregation and harmonization. However, current sequence-to-expression models explain between-individual variation in expression poorly ^31,32^ and capture distal regulatory effects less well than promoter-proximal ones ^33^. It therefore remains an open question the degree to which BioFMs can provide powerful instruments for discovery frameworks such as MR.

Here, we develop, apply, and benchmark BioFM-integrated gene-based association testing (BioFM-GBT) and Mendelian Randomization (BioFM-MR) to their available alternatives from public databases. Our analysis demonstrates general agreement between BioFM-integrated and standard methods, but only mild to modest overlap of genes inferred as trait-associated or trait-causal between them. These differences are shown to be at least partially attributable to a difference in how functional inference is made using the BioFM vs using statistically inferred eQTLs from RNA-seq data in GTEx v8^34^. The remainder is hypothesized to be explained by differences in biology captured by each type of approach. We find that the use of BioFM-inferred QTLs for MR and GBT results adds both discovery power and enrichment for known drug targets over and above the use of GTEx eQTLs for the same task. We find that the combination of the two methods can additionally predict the result of clinical trials with genetic evidence more accurately than the use of traditional QTL instruments, leading us to conclude that the BioFM identified variants explain new and different biology than the statistically-inferred variants. We conclude with recommendations for applying BioFM-integrated GBT and MR methods in practice.

## 2 Results

BioFMs have the potential to supplement current drug target identification tasks based in human genetics by increasing discovery power and predicting exact biological mechanisms for variants identified in genome-wide association studies (**Figure 1a**). We compared the discovery power of association and causal inference for trait-associated protein-coding genes across 19 polygenic trait GWAS from the UK Biobank using (i) BioFM-eQTLs, (ii) additively inferred eQTLs from GTEx v8^34^. The SNP heritability of the 19 tested polygenic traits ranged from 0.14 to 0.75 and was spread across 2,500 loci, 2,404 of which were shared by at least two traits (*cf*. **Methods**, **Figure1b**). Each trait was matched to one tissue in a set of seven trait-relevant tissues, to enable simpler analysis. For example, we evaluated the discovery power of variant weighting and causal estimation in MR using cis-eQTLs in skeletal muscle when analyzing adult standing height. While this is a simplification of trait biology, it allows us to narrow our effect estimates for the purposes of testing. Gene-based testing either used no weights or weights which were estimated squared variant effects on the corresponding principal transcript in the trait-relevant tissue (*cf.* Methods) (**Figure1c**). We benchmarked nine methods to infer significant expression effects from BioFM scores (‘BioFM-eQTL’) using two external datasets, and selected one which performed the best for follow-up BioFM-MR analyses (**Figure 1d**). We first compared BioFM-MR against GTEx-based cis-MR (‘GTEx-MR’) in a small validation set of empirically supported gene-trait pairs before applying each genome-wide across the 19 traits (**Figure1e**). The BioFM-GBT and BioFM-MR analyses are motivated and supported by a novel statistical model for BioFM scores which accounts for BioFM score uncertainty, bias, incorrectly specified direction of effect (DoE), and correlation between scores (**Supplement Section 1**).

**Figure 1:**
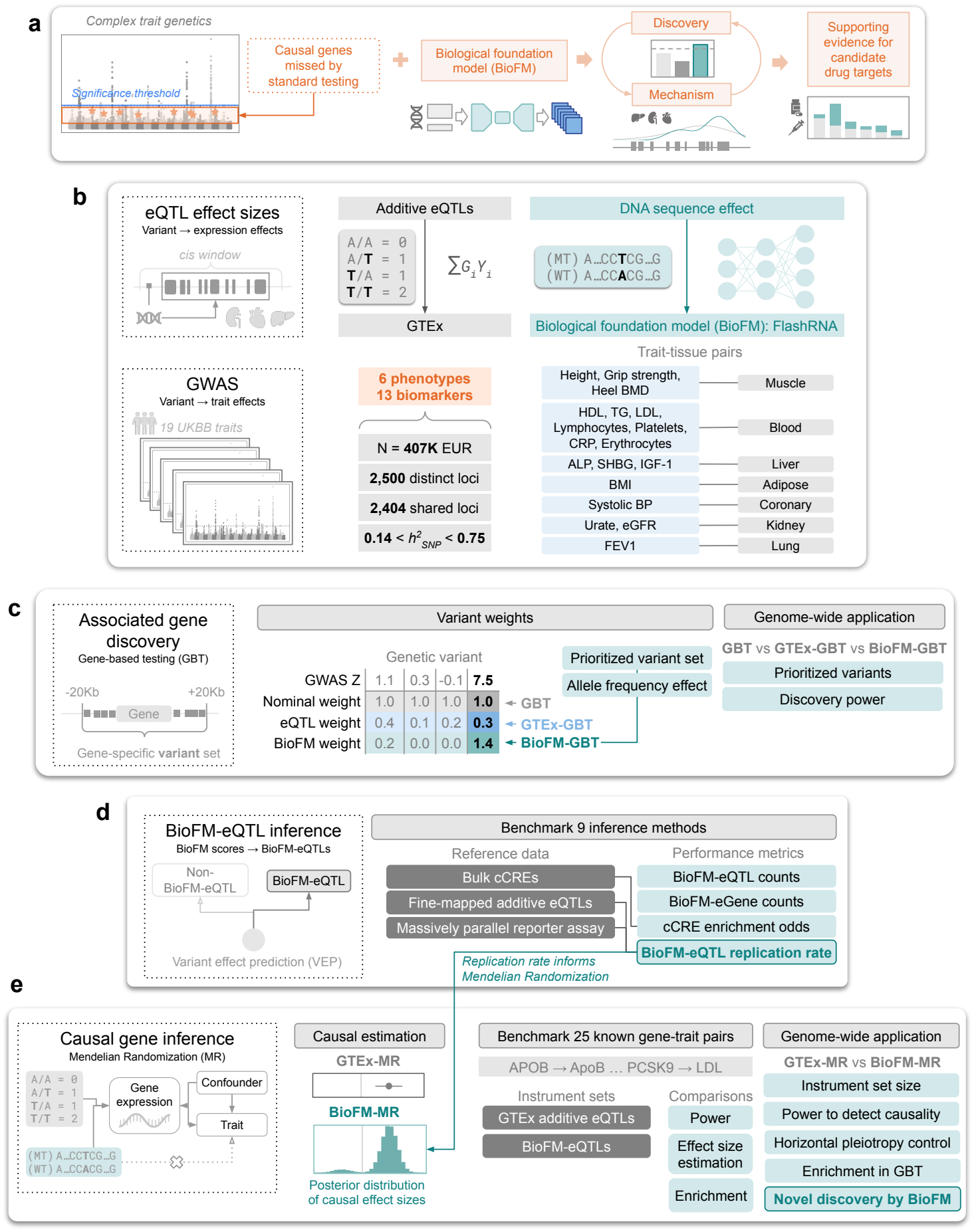
Overview of data and analysis. **a**: Potential role of BioFMs in candidate drug target discovery tasks. **b**: cis-eQTL effect size estimates from GTEx and a BioFM (FlashRNA). GWAS summary statistics for 19 polygenic traits matched to a single relevant tissue each. **c**: Overview of genome-wide application of GBT using nominal weights, GTEx weights, and BioFM weights. **d**: inference of cis-eQTLs using the BioFM (BioFM-eQTLs) and their benchmarking against fine-mapped GTEx eQTLs and eQTLs inferred from MPRA data. **e**: Genome-wide application of cis-MR using GTEx fine-mapped eQTLs and BioFM-eQTLs, and a benchmarking of their results on 25 literature supported gene-trait pairs.

A large number of BioFM models are now available for general use, however a major consideration for the interpretation of genome-wide association studies remain computational tractability of large-scale inference across millions of variants. FlashRNA is an adaptation of Borzoi which uses modern FlashAttention and RoPE (relative positional encoding) to enable approximately 6x inference throughput per second on forward passes through the network ^9,35,36^. We use FlashRNA to generate variant effect scores (see **Supplemental Section 1.1** for score calculations) for each variant in the Neale v3 GWAS release and score its effects on each possible eGene’s RNA-seq tracks within 100,000 base pairs for each of the seven disease-relevant tissues in our dataset ^37^. We use these scores in subsequent analyses.

### 2.1 Gene-based testing

To assess whether FlashRNA scores are informative for identifying gene-based associations, we test for trait associations in gene-specific variant sets with either no variant weights (GBT), GTEx eQTL-informed weights (GTEx-GBT), or BioFM-informed weights (BioFM-GBT) (*cf.* **Methods**; **Supplement Section 2**). We detected 4,935 gene-trait associations across 2,484 protein-coding genes and 19 phenotypes using GBT, 1,935 (39%) of which were not detected using GTEx-GBT or BioFM-GBT after weighting (**Figure 2a**). GTEx and BioFM weights were uncertainty corrected squared effect size estimates (*cf.* **Methods**). Tests are combined using ACAT to derive a joint test across all annotation sets. ^38^ We detected 2,945 gene-traits pairs significant only in GTEx-GBT, and 708 significant only in BioFM-GBT, corresponding to 1,627 and 551 genes, respectively. GTEx-GBT and BioFM-GBT have greater power than GBT when their applied weights are correlated with the corresponding phenotypic associations, and can have less power when their weights are not correlated with the phenotypic correlation (**Supplement Section 2.1**, **Supplement Figures 4-5**). When zero-weights are applied by GTEx eQTL effects or BioFM eQTL effects (*cf.* **Methods**), the gene-specific variant set is pruned, which can increase power ^39^. BioFM-GBT pruned 66% of variants from each variant set on average, while GTEx eQTL effects pruned 49% on average (**Figure 2b**).

**Figure 2:**
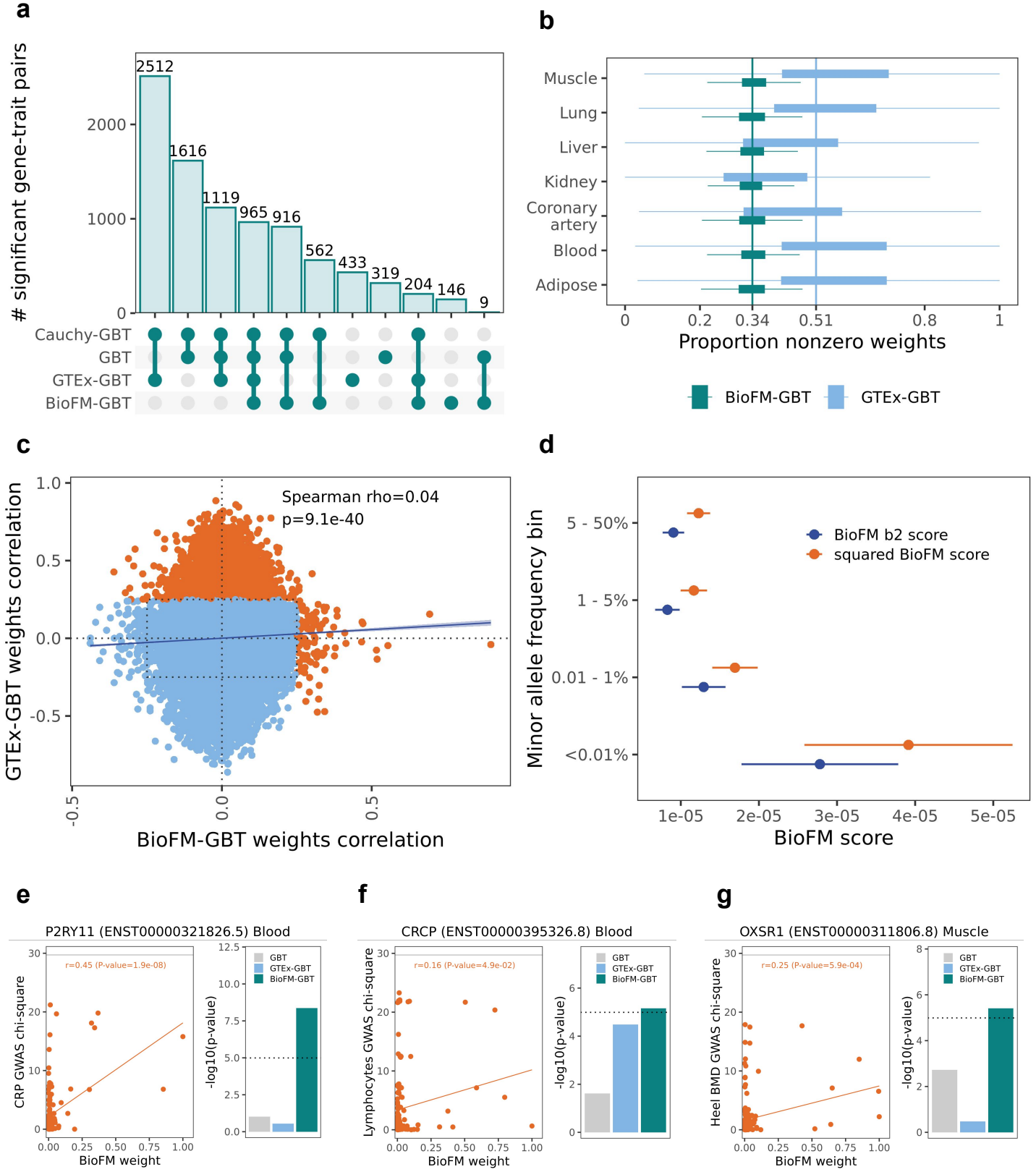
**a**: Counts of significant gene-level associations using GBT, GTEx cis-eQTL-weighted GBT (GTEx-GBT), and BioFM score-weighted (BioFM-GBT) variants for various combinations of tests. **b**: The distribution of the proportion of nonzero weights which are applied to variants in each gene-specific set using either GTEx cis-eQTL weights or BioFM score weights. **c**: Association between GWAS-weight correlation in BioFM-GBT and in GTEx-GBT. **d**: Mean BioFM scores in four UKBB MAF bins. The ‘BioFM b2 score’ is the squared BioFM score minus the squared BioFM score standard error, then clipped at 0. **e-g**: Relationship between BioFM weight and GWAS chi-square statistic for three example gene-trait pairs, and the corresponding gene-based P-values from GBT, GTEx-GBT, and BioFM-GBT. Orange lines are the line of best fit. The horizontal dashed line is the genome-wide GBT significance threshold.

The concordance of GTEx eQTL weights with trait associations matched that of the BioFM score weights with trait associations (Spearman rho=0.04, P-value=9.1 × 10*^−^*^40^; **Figure 2c**), suggesting GTEx and the BioFM are on average capturing some small amount of similar trait-relevant biology.

To better understand why some large BioFM scores were present for variants with large-trait effects, we measured the association between BioFM score and population minor allele frequency (MAF) in the UK Biobank ^40^ (**Supplement Section 2.2**). We found that the average squared BioFM score for ultra-rare variants (UKBB MAF*<*0.01%) was 4.32 times larger than the average squared score for common variants using an unbiased estimator of the squared effect size (MAF*>*5%; P-value*<*0.05; **Figure 2d**). Even a small subset of large-effect variants can increase the discovery power of BioFM-GBT beyond GBT and GTEx-GBT (**Figure 2e-g**; **Supplement Section 2.1.1**). For example, no genome-wide significant variant association with C-reactive protein was detected in the P2RY11 locus, nor was there evidence of association from GBT (P-value=0.948) or GTEx-GBT (P-value=0.288). But the BioFM-GBT test was significant at the genome-wide level (P-value=4.3 × 10*^−^*^9^; **Figure2e**). This power advantage was driven primarily by a single variant (chr19:10112254:A:G; hg38), with contributions from a small set of others (**Figure2e**). The GTEx-GBT and BioFM-GBT tests condition on their weights, so any noise in the weights is statistically adjusted to keep a controlled false positive rate (**Supplement Figure 5**).

### 2.2 Inferring BioFM-eQTLs

In addition to weighting variants by their BioFM scores, we also evaluated various methods to use BioFM scores to infer a nonzero effect on expression. The aggregated difference in predicted RNA coverage across an interval and between two sequences differing by a single mutation is the estimated effect of the mutation on gene expression. Noise in these estimates requires a statistical method to make an inference of nonzero effect (**Figure 1d**, **Supplement Sections 1.2-1.3**). We evaluated nine methods (*cf.* **Methods**) for making a variant-level inference of nonzero effect on expression with BioFM scores to identify ‘BioFM-eQTLs’. These nine methods varied widely in their performance across four metrics: number of inferred BioFM-eQTLs per gene, number of genes with at least one inferred BioFM-eQTL, proportion of variants that were annotated as fine-mapped GTEx eQTLs, and rate of BioFM-eQTL replication in external datasets (**Figure 3a**). For example, using a false discovery rate (FDR) of less than 5% on the BioFM scores and standard errors (SEs) with an assumption of normality led to 203 BioFM-eQTLs per gene on average and at least one BioFM-eQTL for all genes. But less than 0.01% of these FDR-inferred BioFM-eQTLs were replicated in GTEx fine-mapping data and only 23.3% were replicated in massively parallel reporter assay (MPRA) data. GTEx fine-mapped eQTLs have noticeably low power, with only 1,111 protein-coding genes on average having at least one fine-mapped cis-eQTL (posterior inclusion probability*>*0.5; ^41^) in eQTL Catalog ^42^ across 38 tissues. Our newly developed variance decomposition (VCD) method (*cf.* **Methods**) achieved the best balance of performance across metrics, and captures the empirical distribution of BioFM scores better than parametric alternatives (**Supplement Figure 3**). A large advantage of the new method is that it retains power to detect QTLs that is comparable to thresholding based approaches while demonstrating similar performance and enrichment when compared to taking the single best score in the region. One average, VCD inferred six BioFM-eQTLs per gene, 92.7% of genes are inferred to have at least one BioFM-eQTL, and 41.6% (95% CI: 22.0%-59.2%) of BioFM-eQTLs inferred with VCD are replicated in MPRA data, nearly a two-fold increase over the FDR method. A third method (p0.999, 3) in which only variants with absolute BioFM scores in the top 0.1% are inferred as BioFM-eQTLs has a slightly better rate of replication than VCD in MPRA data (46.8%, 95% CI: 19.6%-74.0%), but only 24.4% of genes had at least one inferred BioFM-eQTL and the uncertainty around this MPRA replication rate is larger.

**Figure 3:**
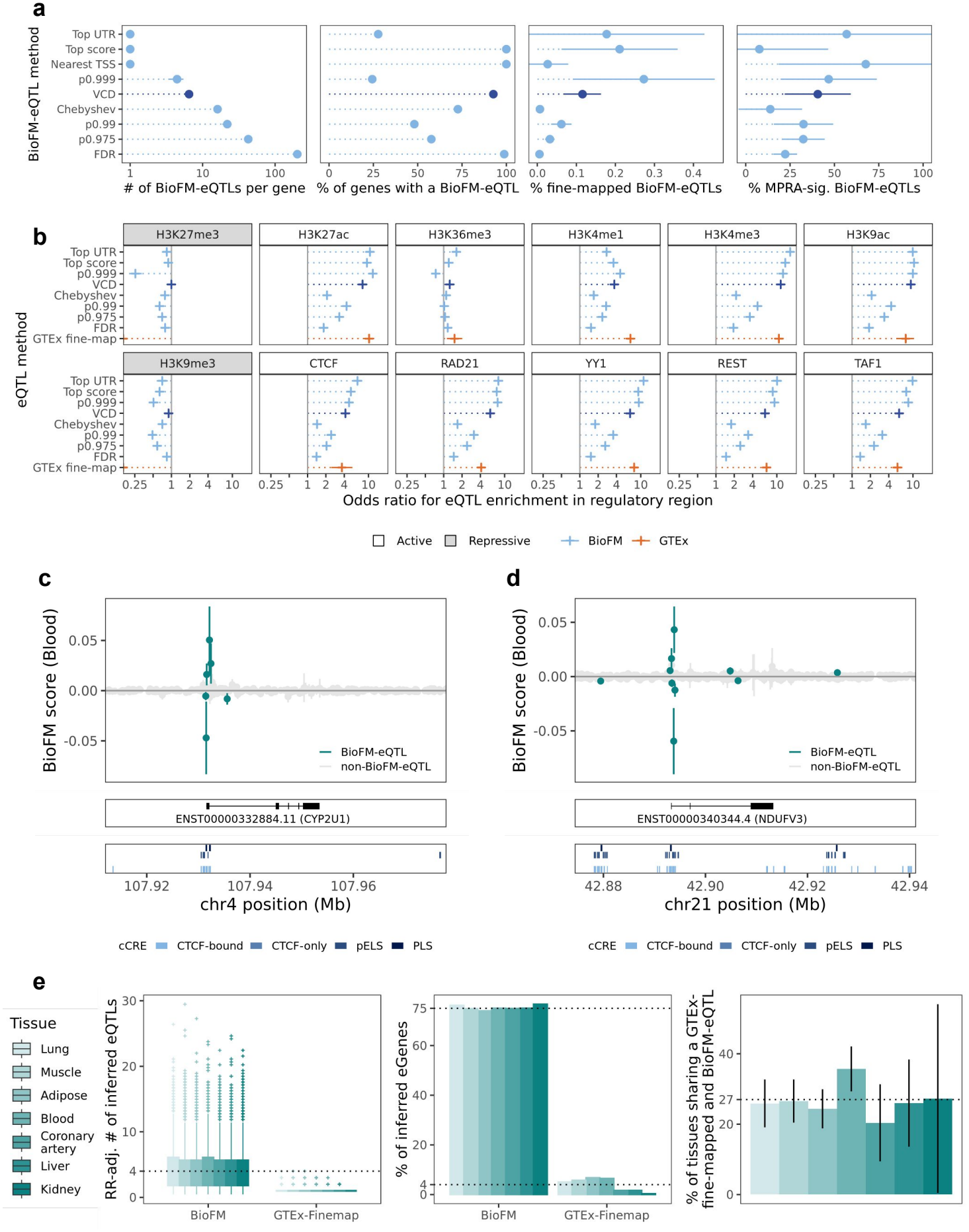
Results of BioFM-eQTL benchmarking and application to seven tissues. **a**: Summary statistics of BioFM-eQTL benchmark performance for nine evaluated BioFM-eQTL inference methods. The VCD method is highlighted because it is inferred to collectively perform best across the four benchmark metrics. **b**: Enrichment of liver BioFM- or GTEx-eQTLs in 12 liver-specific regulatory elements. ‘GTEx fine-map’ refers to fine-mapped liver eQTLs in GTEx. All other methods represented on the y-axis are BioFM-eQTL inference methods. VCD is highlighted. **c-d**: Two examples of variant-level BioFM scores and their distribution and BioFM-eQTL annotation across their corresponding transcript. Candidate cCREs are annotated in the bottom panel. **e**: Summary statistics for BioFM-eQTL inference using ther VCD method when applied to seven tissues genome-wide. ‘GTEx-Finemap’ refers to fine-mapping of GTEx cis-eQTLs.

We next tested whether the variants that we inferred as BioFM-eQTLs were enriched in regulatory regions across the genome. Since disease-associated variants are enriched in candidate cis regulatory elements (cCREs) ^43^, we expected to observe enrichment of BioFM-eQTLs in cCREs from ENCODE ^44^ if they are capturing trait-relevant biology. We found that BioFM-eQTLs were positively enriched in regulatory annotations associated with active CREs, including H3K27ac-marked active enhancers (H3K27ac ChIP-seq) and open chromatin (DNase-seq and ATAC-seq) compared to non-BioFM-eQTLs (**Figure3b**). This positive enrichment closely matched that of GTEx fine-mapped eQTLs compared to non-fine-mapped eQTLs in active elements. In repressive chromatin states marked by H3K9me3 and H3K27me3, we observed an expected negative enrichment of BioFM-eQTLs and, more strongly, fine-mapped GTEx eQTLs (**Figure 3**b). Of interest, the VCD-inferred BioFM-eQTLs appear to have a stronger enrichment in positive elements than negative elements. This negative relationship is expected since these regions are not accessible to the transcriptional machinery. An example of positive enrichment of VCD-inferred BioFM-eQTLs in cCREs is displayed in **Figures 3c-d**. These results show a small set of BioFM-eQTLs inferred near the tail exon positions of CYP2U1 and NDUFV3 that are preferentially inside and near surrounding cCREs ^44^).

When we applied VCD to the seven tissues used in the primary analysis of 19 polygenic traits, VCD inferred nine BioFM-eQTLs on average per gene while GTEx fine-mapping on average inferred 0 eQTLs per gene. The low count of GTEx fine-mapping is at least partially an artifact of the relatively low power of fine-mapping described earlier. After correcting for the approximate 41.6% replication rate of BioFM-eQTLs in MPRA data, VCD is expected to infer four BioFM-eQTLs per gene (**Figure 3e**). This leads to an expectation of 75% of genes with at least one BioFM-eQTL but only 4% genes with a fine-mapped eQTL. In MR applications, this translates to allowing MR to be performed for approximately 75% of genes with BioFM-MR, but only 4% of genes with GTEx-MR. Despite the relatively low power of eQTL fine-mapping, the fine-mapped set of eQTLs is expected to overlap with the BioFM-inferred set by 27%. This may suggest that BioFM-eQTLs and fine-mapped eQTLs measure at least some of the same biology, but that BioFM-eQTL inference may be more powerful than fine-mapping.

#### 2.2.1 cis-MR UKBB benchmark and application

To better understand how VCD-inferred BioFM-eQTLs perform in MR applications, we benchmarked them using BioFM-MR and compared results to a GTEx-based MR application (‘GTEx-MR’). For this benchmark, we used a curated a set of 25 literature-supported gene-trait pairs with strong evidence of bidirectional causality (*cf.* **Methods**). This set included gene-trait pairs such as APOB and apolipoprotein B (ApoB), PCSK9 and low-density lipoprotein cholesterol (LDL), and ALB and albumin. Each method had 16 genes with at least one inferred eQTL, but only 8 genes had at least one using both eQTL methods. The correlation between GTEx-MR and BioFM-MR causal effect estimates in this set of eight was 0.75 (P-value=0.031; **Figure 4a**). The true positive rate (MR P-value*<*0.05) in BioFM-MR was 0.88 (14/16) and in GTEx-MR was 0.75 (12/16). Together, these results suggest close concordance in effect size estimation when using GTEx or the BioFM in MR, but slightly better power on this particular set when using the BioFM based scores.

**Figure 4:**
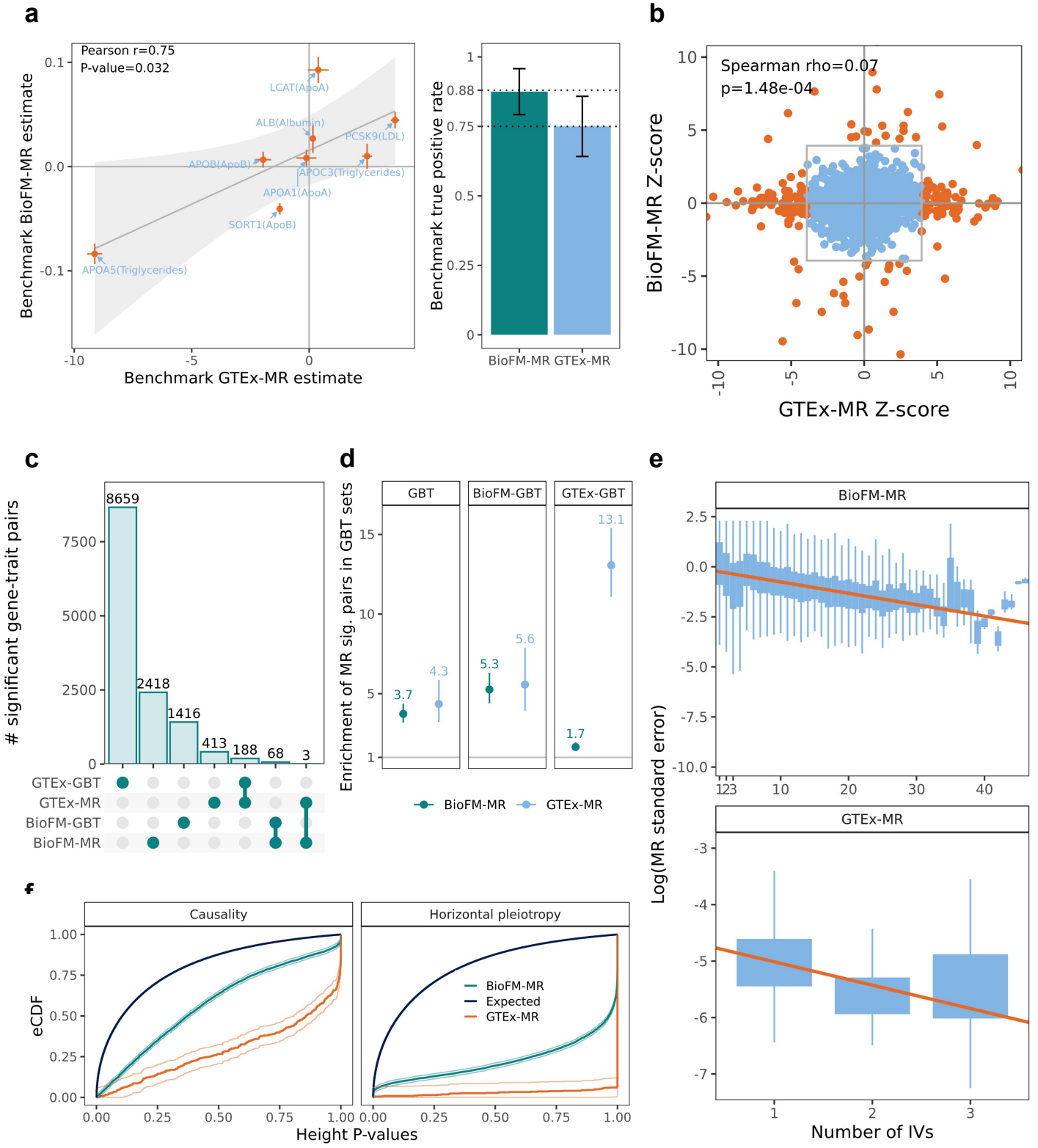
BioFM-MR benchmark and comparison in discovery power and hypothesis testing performance to GTEx-based MR (GTEx-MR). **a**: (left) Relationship between BioFM-MR and GTEx-MR causal estimates for eight literature-supported and gene-trait associations in liver tissue. These eight had both BioFM-MR and GTEx-MR estimates; the full benchmark contained 25 gene-trait pairs. (right) Power of BioFM-MR and GTEx-MR in the same benchmark across all 25 gene-trait pairs. **b**: Relationship between GTEx-MR and BioFM-MR causal estimates genome-wide for 19 polygenic traits. The gray box is the joint null region at the level of genome-wide GBT significance. Point color is determined by location inside or outside of this box. **c**: Counts of common and unique genome-wide significant GBT vs MR results using both GTEx and the BioFM. **d**: Enrichment of MR results in GBT-significant sets, represented as odds ratios and their 95% CIs. **e**: Relationship between the standard error of the MR causal estimate and the number of instruments used in Whole Blood tissue. This tissue was selected to avoid single variants being duplicated. Orange lines are the line of best fit through all points, which are displayed as box plots. **f**: Empirical distribution function (y-axis) of P-values testing causality and horizontal pleiotropy in GTEx-MR and BioFM-MR relative to the expected distribution under the null for each test. Bands around solid lines are 95% CIs.

To account for the non-replication of BioFM-eQTLs in MPRA data, we develop a Monte Carlo-based MR method that marginalizes over both false positive and incorrect direction of effect estimates of the QTL effect. (*cf.* **Methods**). Failing to account for these factors bias the causal effect estimate and greatly reduce the power to detect an effect (**Supplement Section 3.3**). Simple-to-use bias-correction methods are also available, but not optimal here because their resulting causal estimate can become very unstable, even to the point of asymptotically diverging (**Supplement Section 3.4**). When we applied our BioFM-MR method genome-wide to the 19 polygenic traits, the correlation between its ranked Z-statistics and those from GTEx-MR was minimal, at 0.07 (P-value=1 × 10*^−^*^4^; **Figure 4b**). This positive correlation suggests a small sharing of trait-relevant biology explained by each MR method but a large amount of unique signal from the BioFM. GTEx-MR uniquely identified 413 putatively causal gene-trait pairs and BioFM-MR identified 2,418 (**Figure 4c**).

Both MR methods had results which were significantly enriched in their corresponding sets of significant gene-based test results and at a similar rate. Of the 10,019 genes significant in GTEx-GBT, 644 (6.4%) were significant in GTEx-MR; of the 2,557 genes significant in BioFM-GBT, 129 (5.0%) were significant in BioFM-MR (**Figure 4c**). These results suggest a 13.1 times increased odds of GTEx-MR significance in the set of significant GTEx-GBT gene-trait pairs (95% CI: 11.1-15.4) and 5.3x increased odds of BioFM-MR significance in the BioFM-GBT set (95% CI: 4.4-6.3; **Figure 4d**). These results suggest that pre-filtering MR results by association evidence from gene-based testing may lead to better discovery power. Since the gene-based test results use many variants and MR uses few, these two tests should be approximately independent and so a pre-filtering such as this should not meaningfully inflate the false positive rate ^45^.

We next evaluated the performance of the causal inference from MR using both methods. As the number of inferred eQTLs in either GTEx-MR or BioFM-MR increased, the standard error of the causal effect estimate decreased (**Figure 4e**). However, BioFM-MR was significantly more conservative than GTEx-MR, with BioFM-MR having a median causality chi-square statistic of 0.25 and GTEx-MR having 1.04. Under the null of no causality, the expected median chi-square is 0.45, suggesting GTEx-MR has moderate inflation while BioFM-MR has moderate deflation. BioFM-MR also had closer adherence of the empirical distribution of genome-wide causality and horizontal pleiotropy P-values to their expected distributions compared to GTEx-MR (**Figure 4f**). These results show again that BioFM-MR is slightly conservative and GTEx-MR is not, as demonstrated by a slight right skew of BioFM-MR causality P-values and a corresponding left-skew in GTEx-MR.

BioFM-MR can provide specific mechanistic insights which may be less available in gene-based testing. Four examples of BioFM coverage prediction, score calculation, eQTL inference, and MR causal estimation are displayed in **Figure** 5. For CTNNB1, two BioFM-eQTLs were inferred to change its expression in Skeletal Muscle tissue. The largest-effect variant (rs4135387; T*>*A; UKBB MAF=0.44) was predicted to significantly increase gene expression by 1.6% across its principal transcript (**Figure 5a**). This variant was also positively associated with heel bone mineral density (Heel BMD; Estimate=0.011, P-value=1.6 × 10*^−^*^8^). Together with rs41237637 (A*>*T; UKBB MAF=0.01) as BioFM-eQTLs, the BioFM-MR P-value was highly significant (P-value=3.6 × 10*^−^*^9^). This gene could not be detected for a Heel BMD association at the level of gene-based genome-wide significance ^46^ using GBT (P-value=2.9 × 10*^−^*^3^) and could not be tested with GTEx-GBT because it assigned no nonzero weights. But, this association was detected in BioFM-GBT at the level of gene-based genome-wide significance (P-value=1.3 × 10*^−^*^6^). CTNNB1 is the primary signaling molecule in the Wnt/*β*-catenin pathway, which is responsible for cell behaviors which include bone homeostasis ^47^.

**Figure 5:**
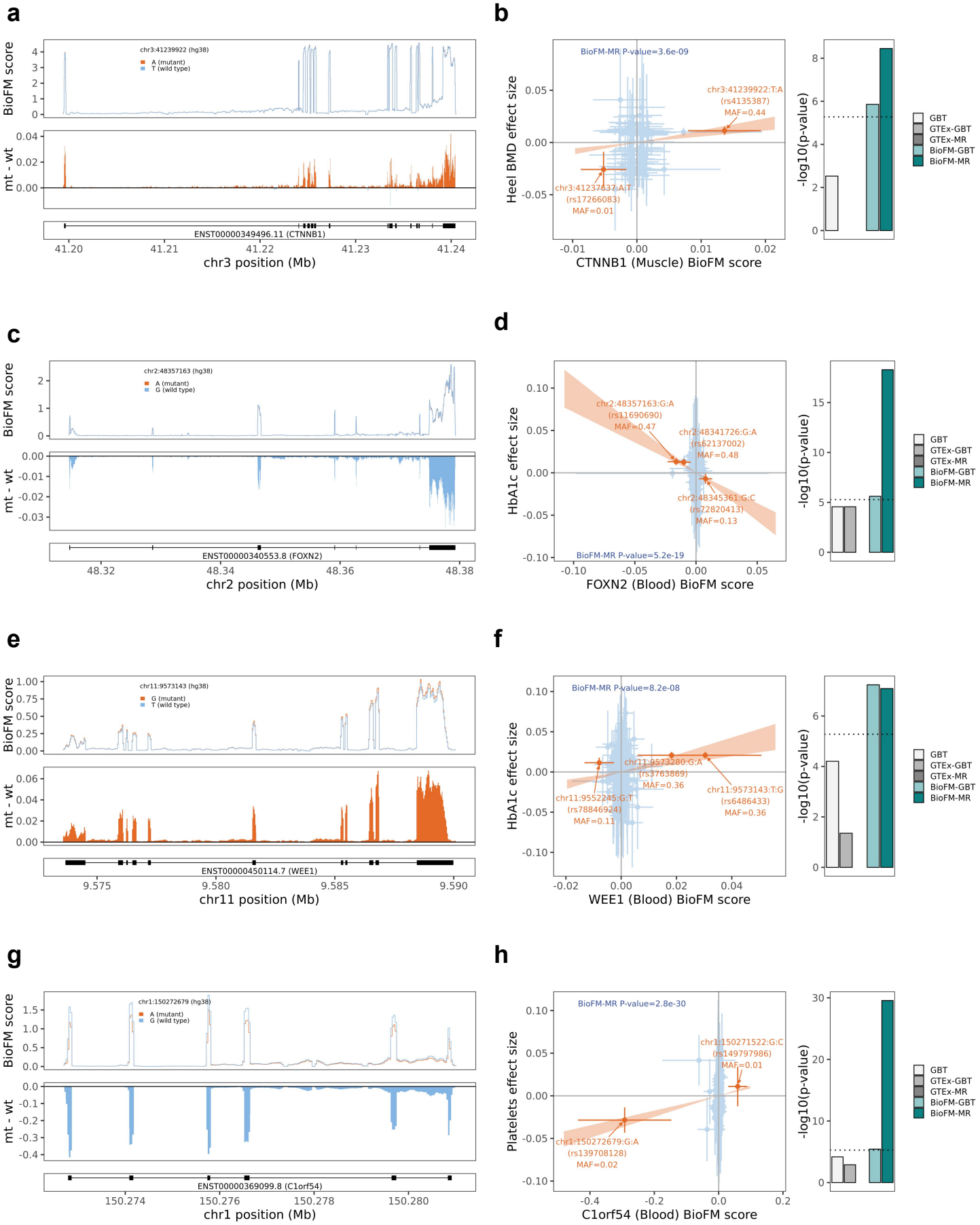
Case studies of gene-trait pairs uniquely detected using BioFM-MR. **a, c, e, g**: Raw BioFM predictions for select variants, genes/transcripts, and tissues on the positive strand. The wild type (‘wt’) represents the base in the reference genome, and the mutant type (‘mt’) a mutation from the reference genome. The transcripts which are displayed are the transcripts using in BioFM-MR. **b, d, f, h**: (left) Each point is a genetic variant (hg38) and axes indicate the corresponding association with that variant. Orange points were used as instrumental variables in BioFM-MR; blue points were not. ‘MAF’: minor allele frequency of the variant in UKBB ^40^ The orange band is the 95% CI for the causal effect estimate from BioFM-MR. (right) GBT and MR significance for each available method, indicated by surpassing the horizontal dotted line.

The rs11690690 G*>*A mutation in FOXN2 was predicted to decrease FOXN2 expression in Whole Blood by 1.6 (**Figure 5b**), and this variant was also positively associated with Hemoglobin A1c (HbA1c) (Estimate=0.013, P-value=1.6 × 10*^−^*^11^). The corresponding BioFM-MR P-value with the remaining BioFM-eQTLs was 5.2 × 10*^−^*^19^, while GTEx-GBT and GBT were only nominally significant (GTEx-GBT P-value=2.8 × 10*^−^*^5^; GBT P-value=2.8 × 10*^−^*^5^). BioFM-MR and BioFM-GBT (P-value=2.4 × 10*^−^*^6^) were the only tests to detect this association at the level of genome-wide significance. The genetic association with HbA1c at FOXN2 has been validated in independent datasets of both diabetic and non-diabetic individuals ^48^, and functional evidence links the FOXN2 locus to metabolic regulation. That is, FOXN2-encoded circFOXN2 recruits PTBP1 to fatty acid synthase (FASN) mRNA, thereby reducing FASN stability and lipid accumulation ^49^. PTBP1 also regulates glucose-stimulated insulin biogenesis and secretion ^50,51^, providing a plausible connection between FOXN2-associated regulatory biology and glycemic control. We additionally find multiple signals that are more novel and have support only from the BioFM, such as WEE1 with HbA1c (BioFM-MR P-value=8.2 × 10*^−^*^8^ from four instruments; BioFM-GBT P-value=5.8 × 10*^−^*^8^; **Figure 5e-f**) and C1orf54 with platelet count (BioFM-MR P-value=2.8 × 10*^−^*^30^; BioFM-GBT P-value=3.7 × 10*^−^*^6^; **Figure 5g-h**). Neither association reached genome-wide significance with GTEx-GBT (P-value=0.044 and 1.3 × 10*^−^*^3^, respectively) or with GBT (P-value=6.2 × 10*^−^*^5^ and 6.7 × 10*^−^*^5^); in both cases higher predicted expression was associated with a higher trait value, with no evidence of global horizontal pleiotropy (P-value=0.99 and 0.75).

#### 2.2.2 Drug target enrichment and clinical trial success

We next evaluated the extent to which GBT- and MR-significant genes were enriched among genes with known drug interactions from the DrugCentral 2027 database ^52^ and could predict clinical trial success for a disease phenotype (*cf.* **Methods**). Nominally-significant BioFM-GBT genes were enriched among drug targets, whereas GTEx-GBT genes showed no evidence of enrichment at nominal or Bonferroni levels (**Figure 6a**). Genes which were Bonferroni-significant in BioFM-MR were positively enriched for drug targets after restricting to gene-trait pairs that used at least four BioFM-eQTL instrumental variables (IVs) (OR=1.22, one-sided P-value=0.037). In general, drug target enrichment was greater when restricting the set of drugs to those with fewer interacting genes. For example, the maximum enrichment of BioFM-MR (4+ IVs) was achieved for drugs interacting with fewer than five genes (OR=1.48, one-sided P-value=0.059; **Figure 6b**). Enrichment also increased with the number of BioFM-eQTL IVs used in BioFM-MR, from OR=0.92 with one IV to OR=2.26 with 20 IVs although the uncertainty estimates increase correspondingly as sample size shrinks (**Figure 6d**).

**Figure 6:**
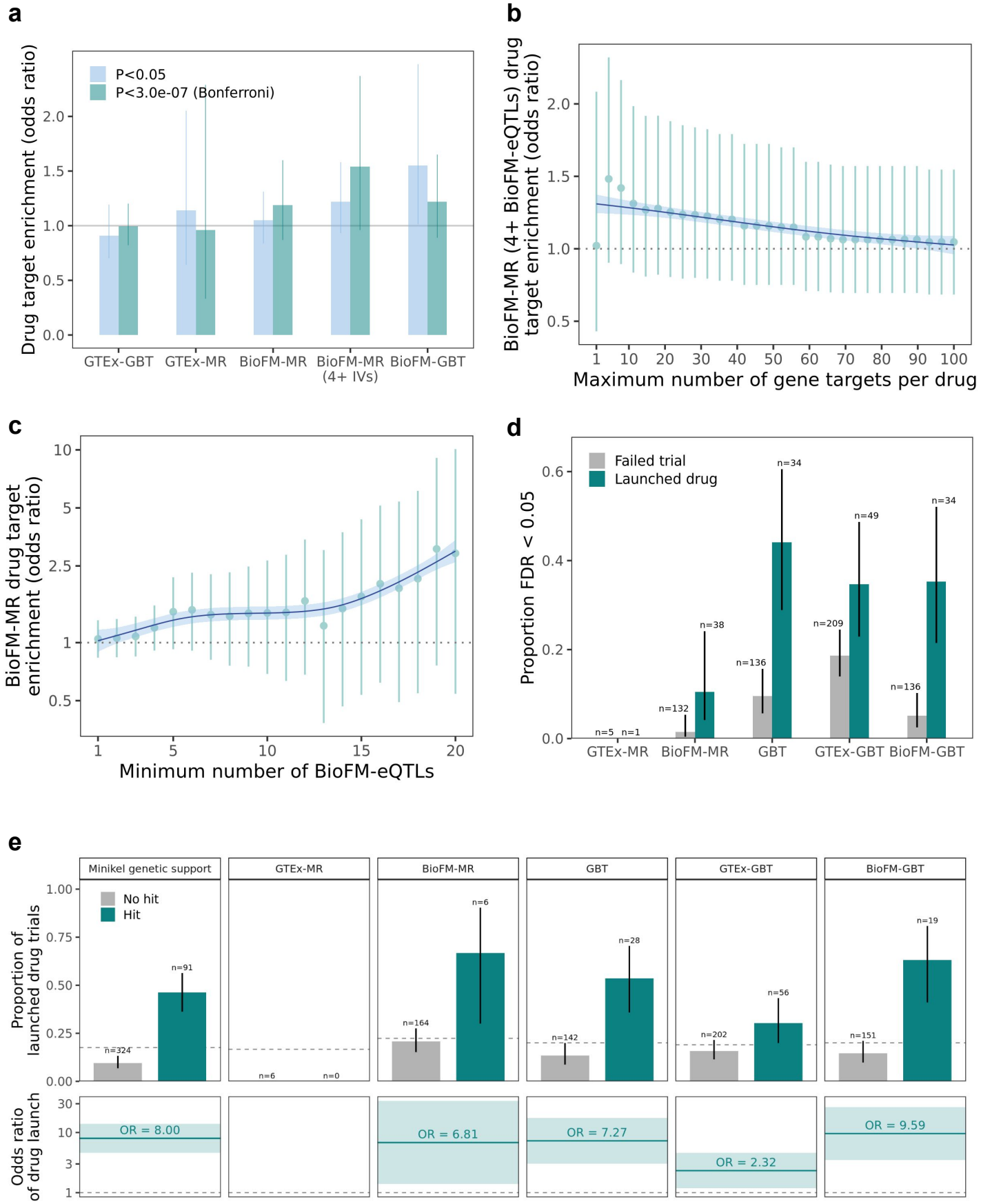
Enrichment for drug targets and clinical trial success. Bars, points, and shaded horizontal lines represent odds ratios for each of figures a, b, and c. Vertical lines and shaded regions indicate 95% confidence intervals (CIs). CIs can overlap 1 but the one-sided test of positive enrichment can still have P-value*<*0.05. **a**: Drug target enrichment among nominally and Bonferroni-significant GBT and MR gene sets. **b**: Drug target enrichment among Bonferroni-significant BioFM-MR genes with at least four BioFM-eQTL instrumental variables (IVs) as the number of allowable genes targeted a drug increases. **c**: Effect of increasing the minimum number of BioFM-eQTLs used as IVs in BioFM-MR on drug target enrichment. **d**: Proportion of failed trials and launched drugs with 5% FDR-significant test results for five methods. **e** (top) Proportion of failed trials and launched drugs in sets of FDR non-significant (gray) and significant (green) test results. (bottom) Odds ratio (95% CI) of a launched drug given a significant test result. ‘Minikel genetic support’ refers to positive genetic support as defined in Minikel et al. ^1^

We next evaluated whether significant gene associations were predictive of clinical trial success. We used the clinical trial data from Minikel et al. ^1^, which includes gene–disease–drug combinations and their clinical development outcomes. We manually mapped the phenotypes tested in our study to the corresponding diseases in Minikel et al. ^1^, retaining only high-confidence mappings (*cf.* **Methods**; **Supplementary Table 1**). We found that BioFM-MR and BioFM-GBT associations were more likely to be significant for gene–disease pairs associated with successful clinical trials (**Figure 6d**). For example, 35.3% of launched drugs had a significant BioFM-GBT association (FDR*<*5%) for the corresponding gene and phenotype, compared with 5.2% of failed trials.

Further, gene–disease pairs with significant BioFM-based associations were more likely to succeed in clinical trials (**Figure 6e**). Among pairs with a significant BioFM-MR association (FDR*<*5%), 67% corresponded to a launched drug, compared to 21% of pairs without a significant BioFM-MR association (OR=6.81, *P* = 0.018). This relationship was stronger in magnitude for BioFM-GBT (OR=9.59, *P* = 1.1 × 10*^−^*^5^), comparable to that reported for the broader genetic support criteria evaluated by Minikel et al. ^1^ (OR=8.00, *P* = 1.3 × 10*^−^*^13^), and weaker for GTEx-GBT (OR=2.32, *P* = 1.5 × 10*^−^*^2^).

Because each source of evidence was evaluated separately, we next asked whether BioFM associations are redundant with genetic support or add to it. Combined BioFM evidence (BioFM-GBT or BioFM-MR) remained associated with trial success after adjusting for genetic support (OR=5.1, 95% CI 2.0–18.0, *P* = 2.1×10*^−^*^3^), with genetic support retaining a comparable association in the same model (OR=7.8, 95% CI 3.3–20.8). The proportion of launched drugs rose from 9.3% among pairs with neither line of evidence to 41.2% with genetic support alone and 84.6% with both (**Supplementary Table 2**). The equivalent analysis using GTEx evidence showed no such effect (OR=1.5, 95% CI 0.6– 3.2, *P* = 0.28), indicating that the additional predictive signal is specific to the BioFM-based tests rather than a general property of expression-informed gene-based testing. BioFM-derived evidence therefore appears complementary to classical genetic support, and may help prioritise among the targets that genetic support already nominates.

**Table 1:** Logistic regression of clinical trial launch on established genetic support and on a significant association, among high-confidence gene–trait pairs with a clinical trial outcome. *P*-values are two-sided Wald tests with standard errors clustered on gene. Genetic support is defined as in Minikel et al. ^1^. Confidence intervals are derived empirically using 2,000 bootstraps.

| Evidence | Term | OR | 95% CI | *P* |
|---|---|---|---|---|
| BioFM (*n* = 195) | Genetic support | 7.84 | 3.14–19.68 | 3.7 × 10<sup>−6</sup> |
|  | BioFM significant | 5.14 | 1.99–18.00 | 2.1 × 10<sup>−3</sup> |
| GTEx (*n* = 259) | Genetic support | 6.72 | 3.24–14.90 | 5.1 × 10<sup>−7</sup> |
|  | GTEx significant | 1.50 | 0.64–3.20 | 0.28 |

## 3 Discussion

Biological foundation models (BioFMs) can estimate variant effects on gene expression, but so far they have not been well integrated with the existing genetic epidemiology toolbox for candidate drug target discovery. We demonstrated two ways in which a BioFM can be leveraged for this task and benchmarked performance against popular alternatives and external reference data. When integrating BioFMs with gene-based testing (GBT) and Mendelian Randomization (MR), we showed that BioFMs indeed can detect trait associations which are not detected with standard (GBT) or alternative (GTEx-GBT) approaches. The gene-level trait association evidence inferred using BioFMs was in general supported by evidence from additive eQTLs, but still the recovered gene sets from each approach were largely independent.

All forms of GBT use a gene-specific variant set and test the null hypothesis that no variant in the set is associated with the trait. BioFM-GBT is a specific instantiation of GBT in which each variant receives a weight that is proportional to its squared BioFM score in a biologically relevant context, such as gene expression in a trait-relevant tissue. We saw that BioFM-GBT discovered hundreds of gene-trait associations not detected in GBT. This gain in discovery power coincided with the BioFM assigning significantly larger weights to rarer variants, a phenomenon consistent with the relatively larger contribution of rare variants to some complex traits (e.g., Yengo et al. ^53^). We showed through examples that even a single variant with a large trait and BioFM-predicted functional effect can drive the power gains that we observed (**Supplement Section 2.1.1**). Further, when we considered variant weights from additive eQTLs (GTEx-GBT) in our genome-wide application, we observed only small overlap between genes significant in both BioFM-GBT and GTEx-GBT. This suggests that the two eQTL estimate methods can capture distinct aspects of trait biology. As supported by the genome-wide results set and specific examples such as this, BioFM-GBT represents a new gene-based candidate target discovery test that can supplement the application of standard tests from statistical genetics (e.g., Lorincz-Comi et al. ^39^, De Leeuw et al. ^54^, Berrandou et al. ^55^, Hu et al. ^56^).

At the variant-level, the field is just beginning to develop ways to infer nonzero effects on expression from BioFM scores. Equally, there is a lack of benchmarking of BioFM-inferred eQTLs (BioFM-eQTLs) against inferred eQTLs from reference datasets such as additive eQTLs from GTEx fine-mapping ^42^ or MPRA experiments ^57^. We developed and benchmarked multiple methods that receive BioFM scores and return an inference of nonzero effect. These results showed that BioFM-eQTLs are at best mildly annotated by reference eQTL datasets of additive effects, possibly because these datasets have been constructed primarily to test hypotheses around additive QTLs only. More specific and fit-for-purpose data such as tissue-specific MPRAs may be needed to validate the systematic differences between BioFM-eQTLs and GTEx fine-mapped eQTLs. Of the BioFM-eQTLs which were inferred, we observed strong enrichment in all tested regulatory regions, suggesting the BioFM is capturing true biology and BioFM-eQTLs have real potential to affect gene expression. For example, we inferred six BioFM-eQTLs for CYP2U1 in Whole Blood tissue. These six BioFM-eQTLs were positioned directly in and around CTCF binding, promoter, and enhancer sites. Future work may evaluate the extent to which including additional cell type-specific regulatory channels in the encoded sequence input to the BioFM can improve the external replication rates of BioFM-eQTL inference downstream ^58,59^. But, even after considering the relatively low annotation rate of BioFM-eQTL inference, we still observed more inferred BioFM-eQTLs than fine-mapped additive eQTLs in terms of eQTLs per gene and genes with an eQTL. Across seven tissues, we also observed that approximately 27% of genes had at least one variant that was both an inferred BioFM-eQTL and a fine-mapped additive eQTL. Together, these results suggest that the additive and sequence-based approaches to eQTL inference may be measuring at least part of the same biology, but that BioFM-eQTL inference may be more powerful in some contexts.

When we used these BioFM-eQTLs in Mendelian Randomization (MR), we observed closer adherence of causality and horizontal pleiotropy P-value distributions to their theoretical expectation compared to MR performed with fine-mapped GTEx-eQTLs. This is due at least in part because BioFM-based MR (BioFM-MR) was significantly more conservative than MR using fine-mapped eQTLs (GTEx-MR), which was more anti-conservative. GTEx-MR inferred causality for 3.6% of its tested gene-trait pairs, whereas BioFM inferred causality for only 1.6%. Despite being over 2 times more conservative, we were able to test roughly 19 times more genes with BioFM-MR compared to GTEx-MR. This is because 75% of genes on average had at least one BioFM-eQTL compared to the 4% with at least one fine-mapped eQTL. When we were able to perform MR with both methods, they only both inferred significance in a minority of cases. Each were enriched for MR significance in their corresponding GBT sets, and GTEx-MR more so than BioFM-MR. In a benchmark set of literature-curated likely causal gene-trait pairs (*cf.* **Methods**) - including APOB and apolipoprotein B ^60^, PCSK9 and low-density lipoprotein cholesterol ^61^-we observed strong concordance between BioFM-MR and GTEx-MR causal effect estimates. This matched earlier observations from GBT of possibly shared biology captured by both methods and confirmed that BioFM-eQTLs were finding directions consistent with expectation from biology. In this benchmark, BioFM-MR was slightly more powerful than GTEx-MR, recovering 88% of pairs compared to 75% from GTEx-MR. Part of this power gain is attributable to the expected 3 times increase in the number of inferred eQTLs of BioFM-MR than GTEx-MR.

BioFM-MR was also able to detect gene-trait relationships that were missed by unweighted GBT, GTEx-GBT, or GTEx-MR. When also supported by significance in BioFM-GBT, this set contained only 23 gene-trait pairs out of the 145,626 we tested. This relatively low frequency was contrasted with the 708 that BioFM-GBT detected which neither GBT nor GTEx-GBT detected. This suggests that BioFM-GBT may be well positioned as a novel candidate target discovery tool, while BioFM-MR may be better positioned as a tool for mechanistic insight and trait biology via variant-level effects. For example, the CTNNB1 association with heel bone mineral density (Heel BMD) was first detected by BioFM-GBT, the BioFM-MR provided a possible biological mechanism. The rs4135387 T*>*A variant sits on the 3-prime UTR of ENST00000349496.11, the canonical CTNNB1 transcript, and was predicted by the BioFM to increase expression in skeletal muscle. This same variant was positively associated with increased heel bone mineral density and so BioFM-MR estimated a positive causal effect of CTNNB1 expression in skeletal muscle on Heel BMD. CTNNB1 encodes *β*-catenin/Wnt signaling, a master regulatory of bone health ^62^, and knocking out CTNNB1 or mice or otherwise impairing Wnt signaling can cause severe bone loss ^47,63^. These examples demonstrated how BioFM-MR can complement other candidate target discovery methods by providing insight into possible biological mechanisms through which variant effects contribute to trait associations.

In addition to their discovery power, BioFM-GBT and BioFM-MR were positively enriched for drug targets, providing external support for their potential utility in candidate drug target discovery. Drug target enrichment was generally greater for drugs with fewer gene interactions, suggesting that the identified genes may be particularly relevant to more specific therapeutic mechanisms. The enrichment of BioFM-MR-significant genes for drug targets also increased with the number of BioFM-eQTL instrumental variables used. We then asked whether BioFM evidence carries information about trial success beyond what established genetic support already provides. Because odds ratios for different tests are computed over different sets of testable gene–trait pairs, we estimated both terms within a single logistic model of trial outcome rather than comparing them separately. Among 195 high-confidence gene–trait pairs with both a trial outcome and a BioFM result, combined BioFM evidence remained associated with launch after adjusting for genetic support from Minikel et al. ^1^ (OR= 5.14, 95% CI 1.99–18.00, gene-clustered *P* = 0.002), whereas the equivalent GTEx evidence was not associated with launch in the 259 pairs on which it could be evaluated (OR= 1.50, 95% CI 0.64–3.20, *P* = 0.28). The size of this effect did not depend on whether genetic support was present (interaction *P* = 0.47), consistent with BioFM evidence contributing a largely independent axis of target evidence rather than acting as a proxy for existing genetic support. In the underlying proportions, 11 of 13 pairs (85%) carrying both genetic support and BioFM evidence reached launch, against 14 of 34 (41%) carrying genetic support alone; these counts are small, so the proportions illustrate the fitted model rather than independently estimating it. Together, these findings suggest that BioFM-integrated methods can identify biologically relevant candidate drug targets with real-world therapeutic potential, and that they do so partly through signal which standard statistical genetics methods do not capture.

Our study is strengthened by its staging of widespread application on benchmark analyses, and by its direct comparison of BioFM to non-BioFM discovery methods from genetic epidemiology. Our study is also strengthened by its theoretical support for BioFM-integrated GBT (**Supplement Section 2**) and MR (**Supplement Section 3**). These tests are emerging in the literature and we provided a practical and theoretical evaluation of their performance in genome-wide applications. Our study is limited by a possible incongruence between the reference genome sequence and population haplotypes. The BioFM variant effect estimate is made in the local context of the reference genome, but this local context may not be observed in the population. We also did not apply any gene prioritization methods in gene-dense loci, so GBT and MR tests may not be independent. All significance thresholds used the principle of a gene-based Bonferroni correction ^46^. Additionally, the applied BioFM has no cell type resolution since bulk measures of gene expression were used to train the BioFM. Future work may aim to estimate variant effects and infer cell type-specific BioFM-eQTLs by training on cell type-specific expression profiles (e.g., Cui et al. ^64^).

A number of practical statistical recommendations have arose from our theoretical evaluation of BioFM-integrated hypothesis testing methods such as BioFM-GBT and BioFM-MR (**Supplement Sections 2-3**). The observation of false positive BioFM-eQTLs we observed, and of directional discordance of variant effects observed previously ^32^, is central to these recommendations which we now outline. BioFM-MR must consider the BioFM-MR false positive and false sign rates, whether in a Monte Carlo framework as we have done or in another. Ignoring these two features which appear inherent in BioFM scores can drastically reduce the power of each method (**Supplement Figures 4, 7**). The bias of BioFM-MR in this case is analytically tractable (**Supplement Section 3.3**), but simple bias-correction can make enormous sacrifices to statistical power just to reduce relatively small biases (**Supplement Figures 7-10**). The correction to any GBT or MR method for these features of BioFM scores will necessarily be underpinned by a statistical model for BioFM scores which accounts for false positive and sign rates, bias, correlation, and uncertainty (**Supplement Section 1.2**). We note that BioFM scores are generally uncorrelated with each other (**Supplement Figure 2**), but have no guarantee to follow any particular probability distribution (**Supplement Figure 3**), and so an assumption of one should be made with caution. BioFM-GBT is mostly robust against these challenges because the transformed BioFM scores (*cf.* **Methods**) are sign-less and effectively conditioned on in the statistical test. BioFM scores which have large bias can still reduce the power of the test, but the test remains statistically valid no matter the bias in BioFM scores because any randomness in BioFM scores is absent in the BioFM-GBT.

We demonstrated the utility of incorporating BioFMs into standard target discovery pipelines from genetic epidemiology. Standard methods and the introduced BioFM-integrated methods are generally in agreement, but each approach detected associations which the other did not. BioFM-GBT represents a simple adaptation to standard gene-based testing that has additional discovery power beyond additive eQTLs. BioFM-MR can be used to generate new mechanistic hypotheses from the fine-scaled RNA coverage predictions at specific locations on a transcript. Our observation of greater power when using BioFM-integrated methods is practically useful in its own right, but also implies that the BioFM is indeed learning trait-relevant biology. This aspect of our results are potentially of greatest importance for candidate drug target discovery tasks, more so than statistical significance or a lack thereof in hypothesis testing. The potential for genetic medicines to be informed by well-trained BioFMs may be better realized after careful application and interpretation of their predictions to trait-relevant contexts.

## 4 Methods

### 4.1 GWAS summary statistics

We used GWAS summary statistics for our analysis of 19 polygenic traits genome-wide and 25 traits in our MR benchmark. All GWAS summary statistics came from UKBB and a set of White British individuals expanded by 19K individuals beyond the canonical set from ^65^. We estimated the SNP heritability of each trait using PLINK 2.0^66^. Counts of total and shared loci were made in the following way. Index variants were identified per trait by LD clumping in PLINK 2.0 with the parameters --clump-p1 5e-8, --clump-p2 5e-8, --clump-r2 0.01, and --clump-kb 1000. Each clump (index variant plus clumped variants) was treated as a locus. A locus was counted as shared if it contained at least one variant that was also an index or clumped variant in a clump from another trait. The minor allele frequencies (MAFs) from this set of individuals was used in the BioFM-MAF comparison made in **Figure 2d**. We first lifted the GWAS summary statistics from GRCh37 to GRChh38 with pyliftover 0.4.1 in Python and harmonized genetic variants by their chromosomes, positions, reference, and alternate alleles. The full set of 19 traits used in our analyses is outlined in **Figure 1b**.

### 4.2 BioFM scores

Variant-level scores from the FlashRNA ^9^ biological foundation model (Github: deepgenomics/flashrna) are aggregated raw RNA coverage predictions in 32-base bins spread across a genomic interval. For each gene, we predicted tissue-specific RNA coverage across the interval spanning the exon set of the APPRIS principal transcript for each gene ^67^. We then aggregated predictions made inside the boundaries of each exon - excluding introns - by taking the mean difference in predicted RNA coverage between two grch38 sequences/haplotypes of length 524Kb. One haplotype was exactly the reference genome (‘wt’) and the other was the reference genome with a single base in the center of the window mutated (‘mt’). Positive variant scores indicated an estimated increase in expression of ‘mt’ over ‘wt’. We generated variant scores for all variants in the UK Biobank GWAS summary statistic variant set ^65^ which fully contained a protein-coding gene within a ±50Kb window surrounding it. We lifted these GWAS data from grch37 to grch38 using pyliftover v0.4.1 and scored variants in grch38. This produced variant scores for 9,451 protein-coding genes. We estimated standard errors (SEs) using the standard sample variance estimator of the mean, then inflation-corrected them to achieve a global inflation factor of 1 (**Supplement Section 1.2.1**). This ensured that BioFM scores were not too small and that BioFM-eQTL inference did not have an overly inflated false positive rate. We note in **Supplement Section 1.2.1** inflation-correction is recommended because of possible positive spatial autocorrelation between BioFM RNA coverage predictions made at physically proximal locations across the transcript. When predictions are spatially auto-correlated, which cannot be evaluated theoretically or empirically in a computationally efficient way, the sample variance estimator will use an effective sample size that is smaller than it should be (**Supplementary Figure 1**).

In BioFM-GBT, we transformed BioFM scores to produce BioFM weights. Let *X_ijk_* be the variant score for the *i*th variant, *j*th gene, and *k*th tissue. The BioFM weight *ω_ijk_* was:

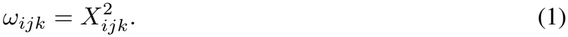

The BioFM-GBT test is a quadratic form with positive weights (see below), so the squaring is natural.

### 4.3 GTEx eQTLs

We used two GTEx-v8 datasets: (i) all cis-eQTL association estimates, (ii) fine-mapped cis-eQTLs ^68^. We downloaded tissue-specific GTEx-v8 fine-mapped eQTLs from eQTL Catalog ^42^. These eQTLs were fine-mapped using the Sum of Single Effects (SuSiE) model ^41^ and we inferred variants with posterior inclusion probability (PIP) greater than 0.5 as instrumental variables in MR. We used the effect size estimates and SEs from the full dataset of all cis-eQTL association estimates in MR. This produced a set of 628 unique variants corresponding to 580 genes which were fine-mapped and used in MR. The full GTEx-v8 dataset of cis-eQTL association estimates was downloaded directly from the public repository. These values were transformed then used as weights in GTEx-GBT. With the raw effect size estimate of the *i*th variant for the *j*th gene in the *k*th tissue as *β̂_ijk_* we used the weight *w_ijk_*:

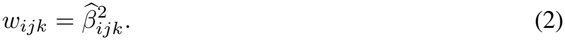

### 4.4 Candidate cis-regulatory elements

We used reference datasets of candidate cis-regulatory elements (cCREs), fine-mapped GTEx-v8 cis-eQTLs, and massively parallel reporter assay (MPRA) data. We downloaded cCRE data from the ENCODE Consortium ^44^ across all tissues and included putative CTCF-bound, CTCF-only, proximal enhancer-like signature (pELS), and promoter-like signature (PLS) regions.

### 4.5 Fine-mapped GTEx cis-eQTLs

Fine-mapped GTEx-v8 cis-eQTLs were retrieved from the same location as in the same analysis, namely in grch38 from the eQTL Catalog ^42^. We used fine-mapped cis-eQTLs from liver tissue for the benchmarking results reported in **Figure 3a** and all available genes which overlapped a larger set of 12 million scored variants not selected using UKBB. This produced a set of 1,948 genes with at least one fine-mapped cis-eQTL.

### 4.6 Massively parallel reporter assay (MPRA) data

We retrieved MPRA data from Siraj et al. ^57^ across the following five diverse cell types: HEPG2, A549, HCT116, K562, and SK-NS-H. Preliminary analyses revealed only a loss in MPRA power by restricting MPRA hypothesis testing to a single cell type, so we used the aggregated inference across all cell types provided by the authors. Since this was a simple union-intersection test, so we penalized the permitted false discovery rate of 5% to account for the 5 independent tests which were performed across the cell types.

### 4.7 Drug-target interaction data

We used drug-target interaction data from DrugCentral 2027^52^. We specifically used the drug.target.interaction.tsv.gz file from drugcentral.org/download. This included a set of 2,897 unique human drugs and 2,710 genes interacting with at least one drug. We then filtered only to the 1,788 drugs and their 803 gene targets where the drug mechanism of action was curated (MOA==1), the pChEMBL binding activity score was at least six (ACT>5; Bento et al. ^69^), and the drug interacted with five or fewer genes. We performed the analysis presented in **Figure 6b** where this final filter was not applied directly, but in all other analyses we applied this filter. This was done to retain only drugs which were at least moderately specific in terms of their gene interactions.

### 4.8 Clinical trial success data

We obtained clinical trial data from Supplementary Table 1 of Minikel et al. ^1^, which includes therapeutic indications, target genes, and clinical development outcomes. We considered a target–indication pair successful if its maximum development phase was recorded as ‘Launched’, indicating that the drug was approved and marketed as of December 22, 2022. Otherwise, a pair was considered unsuccessful if it failed to progress from phase 1 to 2, phase 2 to 3, or phase 3 to approval. Pairs with no definitive outcome were excluded from the analysis. To match clinical trial indications to the 19 UK Biobank (UKBB) phenotypes in our study, we manually mapped UKBB phenotype codes from Neale Lab ^65^ to disease terms defined by Medical Subject Headings (MeSH) in Minikel et al. ^1^. We assigned each mapping a confidence level based on how closely the phenotype corresponded to the disease (**Supplementary Table 1**). For example, we mapped standing height to dwarfism (D004392), pituitary dwarfism (D004393), and acromegaly (D000172), but assigned these mappings at most moderate confidence because they represent specific disorders of growth rather than height variation more generally. In contrast, we assigned high confidence to the mapping between LDL cholesterol and hypercholesterolemia (D006937), and from body mass index (BMI) to obesity (D009765). We retained only high-confidence mappings for subsequent analyses, resulting in 25 phenotype–disease pairs.

### 4.9 Gene-based testing

Gene-based testing used a quadratic form with the so-called GenT method ^39^. This method uses a Gamma approximation to the quadratic form which is a weighted sum of GWAS chi-square statistics. The weights we used depended on whether we were performing GBT (unweighted), GTEx-GBT (additive eQTL-weighted), or BioFM-GBT (BioFM score-weighted). Let **z** be the vector of GWAS Z-statistics with LD correlation matrix **R**. The GTEx-/BioFM-GBT weight matrices can be generically denoted as **W** ⪰ 0, which is always diagonal and containing non-negative values. The gene-based test statistic *T* is:

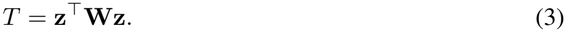

Using GenT, this statistic was compared to a null Gamma distribution paramaterized by quantities which were proportional to **WR** (**Supplement Section 2.1**, see Lorincz-Comi et al. ^39^). We calculated the LD matrix from European descent participants in the UK Biobank ^40^. We formed gene-specific variant sets by collecting all variants within ±20 kilobases from the grch38 gene start and end positions. When the set contains only a single variant, the test is equivalent to the same chi-square test from GWAS. Gene start and end positions in grch38 were retrieved from genomekit v4.3.0 in Python. We show in **Supplement Section 2.1.1** that the power of *T* is maximized when the weights in **W** are used to point the statistic towards directions in which trait associations are the largest. If many variants have large trait effects but low weight, there can be lower power in weighted GBT compared to unweighted GBT (**Supplement Figure 4**).

### 4.10 BioFM-eQTL inference

We presented multiple methods to make an inference of nonzero variant effect on gene expression using BioFM scores. These methods receive raw BioFM variant scores and SEs and return a decision as to whether the variant is a BioFM-eQTL or not. We summarize each method here. The ‘pctile.X’ methods rank order genetic variants by their absolute scores then infer variants with scores in the top 1-X proportion of scores as BioFM-eQTLs. As X approaches 1, less BioFM-eQTLs are inferred. The ‘FDR’ method uses the combination of BioFM score and SE to approximate a P-value under assumed Normality. Then, the Benjamini-Hochberg false discovery rate (FDR) adjustment ^70^ is applied and variants with FDR q-values less than 0.05 are inferred as BioFM-eQTLs. The ‘Chebyshev’ method conversely does not assume a specific probability distribution of the BioFM scores and relies only on Chebyshev’s theorem to make a BioFM-eQTL inference. Basically, if the ratio of squared BioFM score to squared SE exceeds the inverse of the Type I error rate. In our analyses, we used a nominal 5% Type I error rate then Bonferroni-adjusted it for the number of tested variants per gene. The ‘Top score’ method infers the single variant with the largest absolute BioFM score per gene as the single BioFM-eQTL. The ‘Top UTR’ method similarly infers the single variant with the largest BioFM score after restricting the variant set only to the 3-prime and 5-prime UTR regions of the transcript. UTR regions were annotated in grch38 using genomekit v4.3.0 in Python This method is therefore not guaranteed to infer at least one BioFM-eQTL per gene if none of the scored variants reside in the UTRs. The ‘Nearest TSS’ method essentially ignores the BioFM score and SE of each variant and just infers the single BioFM-eQTL per gene as the variant which is closest to the transcription start site (TSS).

The ‘VCD’ method attempts to fit a two-component mixture model to the gene-tissue-specific empirical distribution of the ratio of BioFM scores to their SEs. Groups are inferred using posterior Gaussian densities with fixed-0 means and a 0.999 null prior. This null prior encodes our hypothesis that approximately 0.1% of variants per gene actually change its expression. Group membership are initialized using two Gaussian distributions: one with variance 1 and the other with variance 2. If no variant is initially inferred as a BioFM-eQTL using these variances, the top 10% of variants are initially inferred as BioFM-eQTLs. This is done to initialize the expectation-maximization (EM) algorithm. EM then proceeds to update variance estimates in each group and ultimately returns an inference decision for each variant based on their posterior probabilities of group membership.

### 4.11 Mendelian Randomization

We performed Mendelian Randomization (MR) genome-wide with 19 polygenic traits and two sources of cis-eQTL effect sizes: (i) GTEx, (ii) BioFM. In GTEx-MR, when the number of instrumental variables (IVs) available for MR exceed two, we applied the Iterative MR and Pleiotropy (IMRP) MR method ^71^. When the number of IVs was less than three, we applied the inverse-variance weighted (IVW) MR method ^72^. In BioFM-MR, when the number of IVs was less than five but greater than two, we applied IMRP. When the number of IVs was less than three, we applied IVW. The restriction on the number of IVs allowed before performing IMRP is that IMRP makes an adjustment for horizontal pleiotropy by iterating between putative non-pleiotropic IV sets. This iterative process is not well-evaluated at small IV sets such as two. When the number of BioFM-MR IVs exceeded four, we applied a new MR method. This method used the inferred BioFM-eQTL false positive rate *δ*, and its uncertainty *κ*^2^, from our BioFM-eQTL benchmark on MPRA data with VCD. It also used a fixed *a priori* wrong DoE proportion of 0.1^32^.

BioFM-MR estimation proceed in the following way, and is more fully described in **Supplement Section 3.4.4** and **Supplement Algorithm 1**. At the ∗th of 2,000 iterations, we drew *δ^∗^* from a Beta distribution matched to its first two moments by (*δ, κ*^2^), then drew a binary indicator *I^∗^* for each variant in the IV set from a Bernoulli distribution with success probability 1 − *δ^∗^*, and filtered to the *I^∗^* = 1 set. This removed a random set of BioFM-eQTLs from the IV set at a rate approximately equal to the MPRA non-replication rate. Where no IVs were left, the next iteration began. For any remaining IVs, we then drew a sign adjustment *D^∗^* from a Categorical(−1, 1) distribution with the *P* (*D^∗^* = −1) = 0.1 and multiplied each BioFM score by its corresponding *D^∗^* value. This produced a set of randomly pruned and sign-flipped BioFM scores. We used these updated scores to perform MR with the raw GWAS data. After performing MR across all successful iterations, we returned the median MR estimate and median absolute deviation of the estimates across iterations. This pair of values represented the estimated causal effect size and our uncertainty about it. The choice for robust estimators of location and scale of the sampled distribution of MR causal estimates was made primarily because of the relatively low observed annotation of BioFM-eQTLs in our MPRA benchmark. In many iterations of this estimation process, only a few variants may have remained relative to the full size of the original set. This can make the final empirical distribution of estimates across iterations a mixture of low-variance and high-variance estimates. The robust estimators stated above attempt to account for this possible difference in scale and focus only on the bulk of the empirical distribution to make the final estimate and calculate its SE without a large influence from outliers.

Much simpler bias-correction methods exist when the BioFM-eQTL non-replication rate and wrong DoE rates are each high (**Supplement Section 3.4**), but this can come at a substantial loss of power and can even make the causal estimate numerically undefined (**Supplement Figure 9**). We therefore used the iterative process just outlined. This procedure closely mirrors the hypothesized data-generating process for the BioFM scores under their statistical model (**Supplement Section 1.2**) and accounts for two important sources of uncertainty.

We calculated global horizontal pleiotropy statistics for each gene-trait pair and MR method, the P-values for **Figure 4f**. Small P-values in these tests represent stronger evidence of horizontal pleiotropy remaining after causal estimation. These statistics were the residual of GWAS effect size estimate minus the BioFM scores scaled by the estimated causal effect of gene expression on the trait. The variances of these differences were calculated using the delta method as outlined in ^71^.

### 4.12 Directional gene-trait benchmark definition

In order to understand the rate at which BioFM-MR identifies both the correct causal gene target and the causal direction of trait modulation, we curated a benchmark of gene-trait pairs with an established link which admits clear directional interpretation. To do so, we augment the list of bidirectional effect genes from ^73^ with two new categories: protein biomarkers which are directly encoded by a gene (e.g. Cystatin C and CST3), and pathway targets which are involved in OMIM phenotypes linked to a complex trait (e.g. LoF variants in FGFR3 cause CATSHL syndrome which implies a lower standing height (OMIM 610474)). We verified all associations with the AstraZeneca rare variant burden ^74^ browser to ensure that genetic evidence exists for the same effect and additionally map each phenotype to a UK Biobank trait identifier. This dataset contained 70 gene-trait pairs. We further restricted this dataset to mechanisms active in primarily liver tissues and for which genes show the largest expression in liver tissues from the human protein atlas ^75^. This produced the final set of 25 gene-trait pairs we used in our analysis.

### 4.13 Drug target enrichment

Drug–gene interactions were taken from the DrugCentral 2027 target interaction table ^52^. Interactions were retained if the target organism was human and if either the record was annotated as a mechanism of action or the reported activity value was at least 6 on the − log_10_ molar scale, which removes weak and non-specific binding. Multi-subunit targets, which are recorded as several gene symbols in a single field, were split so that each subunit was matched individually, and records without a gene symbol were dropped. Because drugs annotated against very many genes carry little information about any individual target, only drugs interacting with fewer than six genes were retained; the sensitivity of enrichment to this choice is shown in **Figure 6b**, where the maximum number of genes per drug is varied.

### 4.14 Clinical trial outcomes

#### Trial data and trait–disease mapping

Target–indication records and their clinical development outcomes were taken from Table S1 of Minikel et al. ^1^. Each of the 19 UK Biobank phenotypes was mapped manually to one or more MeSH disease identifiers present in that table, and each mapping was graded *high*, where the disease is defined by or is the extreme of the trait (for example hypercholesterolemia for LDL cholesterol), or *medium*, where the disease is closely related but not defined by the trait. Only high-confidence mappings were retained.

#### Gene–trait pairs

Records were collapsed to one row per gene–phenotype pair, because a single pair can map to several diseases with conflicting outcomes. A pair was labelled as launched if any mapped indication for that gene reached *Launched*, and as genetically supported if any mapped record was classified as a genetically supported target by Minikel et al. ^1^. Tests matching fewer than ten launched or fewer than ten failed pairs were reported with their sample size but no estimate, which excludes GTEx-MR.

#### Reported quantities

Proportions of launched and failed trials in significant and non-significant sets are reported with Wilson 95% confidence intervals, and compared using Fisher’s exact test. Odds ratios of launch given a significant test result are crude (unadjusted) and use the Haldane–Anscombe correction, adding 1*/*2 to each cell of the 2 × 2 table so that the estimate remains defined when a cell is empty; confidence intervals are normal-approximation intervals on the log odds ratio using the Woolf standard error. Because genes recur across traits, uncertainty in the risk difference and in the adjusted estimate below was additionally assessed by a bootstrap that resamples genes, rather than gene–trait pairs, with replacement, retaining all rows belonging to each sampled gene.

#### Evidence beyond genetic support

To ask whether an association predicts launch beyond established genetic support, trial outcome was regressed on both indicators,

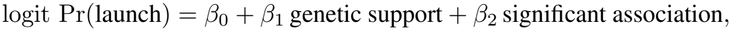

so that *β*_2_ is the association of the test with launch at fixed genetic support. For this analysis, combined evidence for a platform was taken as the smaller of its gene-based and Mendelian randomization *q*-values, so that combined BioFM evidence is significant if either BioFM-GBT or BioFM-MR is, and likewise for GTEx; where only one of the two tests returned a result, that test was used alone. Each platform was evaluated on the pairs for which it returned at least one result (*n* = 195 for BioFM and *n* = 259 for GTEx). Confidence intervals are percentile intervals from the gene-level bootstrap described above and *P*-values are from Wald tests with standard errors clustered on gene.

## Data Availability

Data produced in the present study will be made available upon publication of the associated article

