## Supplemental Methods for "Biological foundation model variant-effect predictions add to genetic support for drug targets"

December 16, 2026

### 1 Statistical properties of BioFM scores

BioFMs can return scores for many biological processes. To match the analyses performed in the main text, we will only consider scores of variant effects on RNA coverage. Much of the results apply to other biological contexts, but the text will only refer to RNA coverage.

#### 1.1 Notation and definitions

BioFM scores can represent a specific combination of the underlying data, for example, the DNA sequence, transcript, position on the transcript, and the scoring function used. Let $X_{ij\ell}^{\text{mt}}$ and $X_{ij\ell}^{\text{wt}}$ respectively represent predicted RNA coverage at the $j$ position of the $\ell$ transcript in a fixed tissue when the $i$th position between the mt and wt sequences is mutated. These predictions are frequently in $\log_2$ scale, but we make no assumption of that here. The total number of positions for which coverage is predicted for this transcript is $J$, and an aggregation of the predictions $(X_{ij\ell}^{\text{mt}}, X_{ij\ell}^{\text{wt}})$ via the chosen BioFM scoring function $f$ is denoted as $S_{i\ell}$.

One example of a standard BioFM scoring function $f$ is the following:

$$S_{i\ell} := f_{\text{mean}}(X_{ij\ell}^{\text{mt}}, X_{ij\ell}^{\text{wt}}) = J_\ell^{-1} \sum_{j=1}^{J_\ell} X_{ij\ell}^{\text{mt}} - X_{ij\ell}^{\text{wt}}. \tag{1}$$

Another is

$$A_{i\ell} = f_{\text{ratio}} = \frac{\sum_{j=1}^{J_\ell} X_{ij\ell}^{\text{mt}}}{\sum_{j=1}^{J} X_{ij\ell}^{\text{wt}}}, \tag{2}$$

denoted with the ratio tag because it is a ratio of estimated total expression across the scored positions on the transcript. The $A_{i\ell}$ score is conceptually and mathematically analogous to allelic fold change (aFC) estimates, which represent the ratio of observed expression between two haplotypes [Mohammadi et al., 2017]. When the predicted expression is on the log scale, the $f_{\text{mean}}$ scoring function is also analogous to a scaled log aFC. Or, more exactly, the mean of position-specific aFC estimates at each scored position on the transcript.

#### 1.2 Statistical model of BioFM scores

Key observations

1. A BioFM score can be decomposed into a true effect (subject to a possible sign flip via the DoE indicator $I_{i\ell}$), an additive bias, and noise. Whether this bias is negligible should be considered on a per variant-transcript-tissue-scoring-function basis rather than assumed away globally
2. The naive per-variant variance estimator for BioFM scores computed from mutant/wild-type coverage differences can be biased downward when neighboring coverage predictions on the same transcript are spatially autocorrelated, since this reduces the effective number of independent predictions contributing to it. Since this degree of autocorrelation is not currently estimable, we consider a post-hoc global adjustment based on observed and target inflation of test statistics.
3. The correlation between BioFM scores from two variants is estimable as their product, and we observe that the median of these products among variant pairs across the genome is 0.

This subsection introduces a statistical model for a single BioFM score $S_{i\ell}$, which contains subscripts for to the $i$th variant and $\ell$th transcript in a fixed tissue. We will focus just on $S_{i\ell}$ from $f_{\text{mean}}$ here - though analogous results apply to $A_{i\ell}$ - and use the following statistical model:

$$\underbrace{S_{i\ell}}_{\text{BioFM score}} = \underbrace{I_{i\ell}}_{\text{DoE}} \underbrace{S^0_{i\ell}}_{\text{true effect}} + \underbrace{\mu_{i\ell}}_{\text{bias}} + \underbrace{\epsilon_{i\ell}}_{\text{noise}}, \tag{3}$$

where

$$\mathrm{E}(\epsilon_{i\ell} \mid I_{i\ell}) = 0. \tag{4}$$

The bias $\mu_{i\ell}$ represents systematic deviations of the BioFM score from the re-signed true variant effect, while the noise $\epsilon_{i\ell}$ captures random fluctuations around the expected score. The bias may be 0 for some variant-transcript-tissue-scoring function tuples, but here we model it in general. The re-signed true effect $I_{i\ell}S^0_{i\ell}$ is the product of two terms, where $S^0_{i\ell}$ represents the underlying true effect size of the variant on the transcript, and $I_{i\ell}$ is an indicator of whether the sign of the BioFM score matches that of the true effect $S^0_{i\ell}$. For example, a `A>T` mutation may be predicted by the BioFM to increase RNA coverage, but in reality it decreases RNA coverage. Or, the `A>T` mutation may in reality not affect gene expression at all. We therefore have:

$$I_{i\ell} = \begin{cases} 0, & \text{if } \operatorname{sign}(S^0_{i\ell}) = 0 \\ 1, & \text{if } \operatorname{sign}(S_{i\ell}) = \operatorname{sign}(S^0_{i\ell}), \\ -1, & \text{if } \operatorname{sign}(S_{i\ell}) = -\operatorname{sign}(S^0_{i\ell}) \end{cases} \tag{5}$$

We will assume that the probability of the random variable $I_{i\ell}$ taking each of its values is fixed across variants and transcripts, so we will use the following notation:

$$P(I_{i\ell} = 1) := \rho, \tag{6}$$

$$P(I_{i\ell} = 0) := \rho_0, \tag{7}$$

$$P(I_{i\ell} = -1) = 1 - \rho - \rho_0. \tag{8}$$

This leads to the following expected BioFM score:

$$\mathrm{E}(S_{i\ell}) = \sum_{z \in \{-1,0,1\}} \mathrm{E}(S_{i\ell} \mid I_{i\ell} = z) P(I_{i\ell} = z) \tag{9}$$

$$= S^0_{i\ell}(2\rho + \rho_0 - 1) + \mu_{i\ell} \tag{10}$$

which is the product of multiplicative DoE bias and additive bias which may be 0. The result shows that as directional concordance $\rho$ approaches 1, the BioFM score approaches the true underlying effect size $S^0_{i\ell}$ plus any additive bias $\mu_{i\ell}$. As the directional concordance $\rho$ approaches 0 and $\rho_0$ approaches 0, the expected BioFM score approaches $-S^0_{i\ell}$ plus any additive bias $\mu_{i\ell}$. This means that the BioFM score is expected to have a sign opposite that of the true underlying effect size. For a very large set of BioFM scores, we expect $\rho_0 \approx 1$. But, for a smaller user-selected set of inferred BioFM-eQTLs, the assumption may be that $\rho_0 \approx 0$. We will see later in the Mendelian Randomization section how violation of this assumption can bias causal effect estimates if not considered.

##### 1.2.1 Variance estimation

We can estimate the variance of $\epsilon_{i\ell}$ using the predicted coverage over the transcript. Let $J_\ell$ be the number of positions on the transcript for which coverage is predicted. For the standard ‘mean’ BioFM scoring function from above, we can estimate the variance of $\epsilon_{i\ell}$ as:

$$\widehat{\mathrm{Var}}(\epsilon_{i\ell}) = \frac{1}{J_\ell} \sum_{j=1}^{J_\ell} \left( X^{\text{mt}}_{ij\ell} - X^{\text{wt}}_{ij\ell} \right)^2 := \widehat{K}^2_{i\ell}, \tag{11}$$

which is a calculation of sample variance under the null hypothesis that the mutant and wild type sequences have the same effect on RNA coverage. Note that the magnitude of an observed BioFM score depends on the number of positions over which it is calculated. In general, the bias $\mu_{i\ell}$ will affect the expected value of this variance estimate. But, in practice we will not know $\mu_{i\ell}$ and will either assume it is 0 or subtract it from the observed BioFM scores to make it effectively 0. The estimator $\widehat{K}_{i\ell}^2$ can be biased downward if the BioFM predictions of RNA coverage are correlated for neighboring positions on the transcript. That is, correlation within each variant and across positions on the transcript. This would be a form of spatial autocorrelation that reduces the effecvt sample size which goes into the $\widehat{K}_{i\ell}^2$ estimator.

Figure 1 shows the expected proportion of independent BioFM predictions as a function of the correlation between neighboring BioFM coverage predictions on the transcript. These results use the Jiang et al. [2022] method to calculate independence among a set of correlated random variables and demonstrate that nonzero correlation reduces the effective number of independent predictions. When this correlation is nonzero, the effective number of independent BioFM predictions is lower than the total number of predictions, which can lead to underestimation of the variance if not accounted for. Since the correlation between neighboring BioFM coverage predictions on the transcript is unknown, we can consider a post-hoc adjustment to the variance estimate $\widehat{K}_{i\ell}^2$.

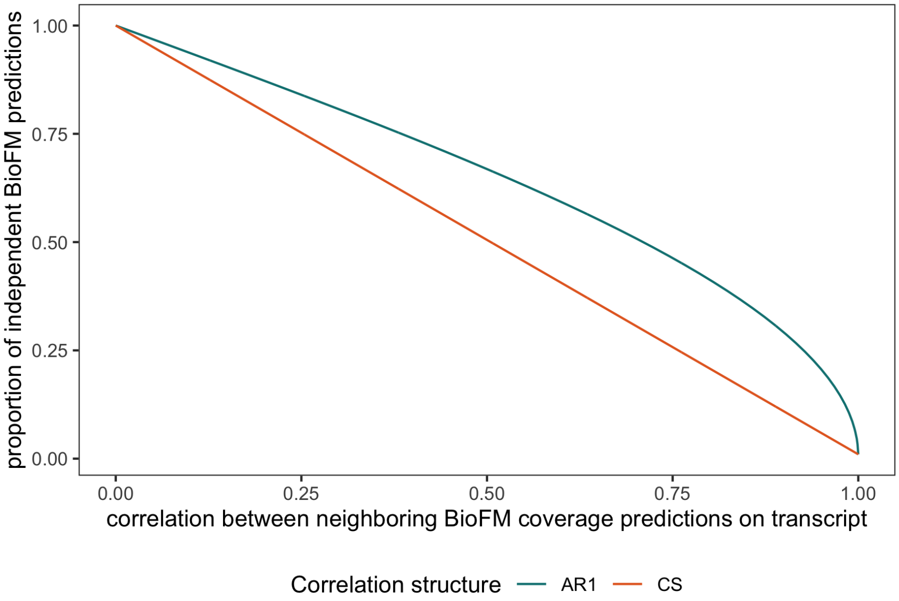

Figure 1: The expected proportion of independent BioFM predictions as a function of the correlation between BioFM coverage predictions on the transcript. The x-axis shows the correlation between neighboring BioFM coverage predictions on the transcript. The y-axis shows the expected proportion of independent/uncorrelated BioFM predictions on the transcript. Two different structures of correlation across the transcript are considered: compound symmetry (CS) and autoregressive of order 1 (AR1). Each takes a single parameter which is the value on the x-axis.

To adjust for this potential nonzero correlation, we can first calculate the mean ratio of squared BioFM score to estimated variance using the nominal variance estimates $\widehat{K}_{i\ell}^2$ for each scored variant across the genome. When less than 50% of variants truly affect expression the mean of this statistic should be close to 1, and any deviation from 1 can be used to adjust the variance estimates to account for the correlation between BioFM predictions. Importantly, this makes some assumptions we should acknowledge. Firstly, this will assume that the structure and magnitude of correlation between BioFM predictions is fixed across the transcriptome, since a constant re-scaling of nominal variances will be applied genome-wide. Secondly, this will assume that the only explanation for deflation of BioFM score variance estimates is spatial autocorrelation between nearby locations on the predicted transcript. This second assumption is more reasonable since, if spatial autocorrelation is totally absent, any BioFM score using a mean of predicted values will be asymptotically normal.

Let $\lambda$ be the observed mean ratio of squared BioFM score to estimated variance calculated across the full set of $M_\ell$ scored variants genome-wide for a fixed tissue and BioFM scoring function. We can then adjust the nominal variance estimates $\widehat{K}^2_{i\ell}$ by this factor to obtain corrected variance estimates:

$$\widetilde{K}^2_{i\ell} = \widehat{K}^2_{i\ell} \times \frac{1}{M_\ell} \sum_{i=1}^{M_\ell} \frac{S^2_{i\ell}}{\widehat{K}^2_{i\ell}}, \tag{12}$$

where

$$\frac{1}{M_\ell} \sum_{i=1}^{M_\ell} \frac{S^2_{i\ell}}{\widetilde{K}^2_{i\ell}} = 1. \tag{13}$$

If there is stronger reason to believe that BioFM scores are as asymptotically normally distributed, then a similar adjustment can be made using the median ratio of squared BioFM score to estimated variance instead of the mean. This would use 0.455 as the target value instead of 1 and is analogous to the genomic control method used in GWAS to adjust for inflation of test statistics.

#### 1.3 Dependence between variant scores

We described a statistical model in Section 1.2 above for a single variant-transcript pair in a fixed tissue and using a fixed BioFM scoring function. In this subsection, we will consider correlation between BioFM scores for neighboring variants scored for the same $\ell$th transcript, in the same tissue, and using the same BioFM scoring function. Let $i$ denote one variant and $j$ denote another. Since the correlation between the BioFM scores for these variants ($S_{i\ell}$ and $S_{j\ell}$) cannot be derived analytically, we will estimate it empirically. Consider the product

$$Z_{ij\ell} := S_{i\ell} S_{j\ell}, \tag{14}$$

with expectation of

$$\mathrm{E}(Z_{ij\ell}) = \underbrace{\mathrm{Corr}(S_{i\ell}, S_{j\ell}) \sqrt{\mathrm{Var}(S_{i\ell}) \mathrm{Var}(S_{j\ell})}}_{\text{Covariance between variant scores}} + \underbrace{\left(I_{i\ell} S^0_{i\ell} + \mu_{i\ell}\right)\left(I_{j\ell} S^0_{j\ell} + \mu_{j\ell}\right)}_{\text{True variant effects and biases}}. \tag{15}$$

After transforming the observed BioFM scores to have sample variance of 1, and assuming that most variants have no true effect on expression, which the model accurately captures via $\mu_{j\ell} = 0$, we can estimate the correlation between BioFM scores for neighboring variants as:

$$\widehat{\mathrm{Corr}}(S_{i\ell}, S_{j\ell}) = \frac{1}{N} \sum_{i,j} Z_{ij\ell}, \tag{16}$$

where $N$ is the number of neighboring variant pairs considered. This is because the true effect, bias, and variance terms in Equation 1.3 effectively drop out.

We estimated the correlation between BioFM scores from variant-variant pairs using Equation 1.3 and the results are displayed in Figure 2. These results show no dependence between FlashRNA scores on average. We used FlashRNA scores from Whole Blood tissue for 100 randomly selected transcripts and 1,000 randomly selected variants per transcript using a distance-based sampling approach. For each sampled pair, we defined a single variant as the index variant and calculated the absolute distance between it and the remaining variants. We sampled a second variant for its pair with probability equal to the inverse of its distance. Nearby variants thus received the largest probability of being sampled and distal variants received the lowest. We did this at at each of 2,000 iterations and calculated the product of their Z-scores. The mean and medians of those products across the 2,000 bootstraps is approximately 0, as displayed in Figure 2. Z-scores were calculated in the following way to ensure no large influence of outliers. First, we divided each BioFM score by its SE. Then, within each transcript, we scaled each BioFM score by subtracting from it the median across variants then dividing by the median absolute deviation across variants. We finally clipped the resulting Z-scores at $(-3, 3)$ to remove outliers.

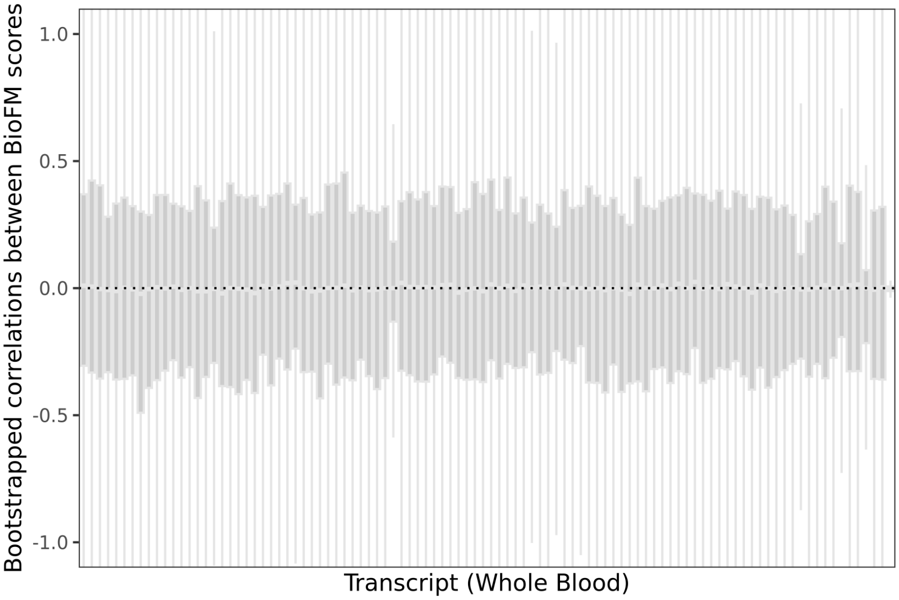

Figure 2: Distribution of estimated correlations between pairs of variant pairs for 100 random transcripts (x-axis) and 1,000 randomly selected variants per transcripts. BioFM scores are from Whole Blood tissue. For each transcript, we calculated the product of BioFM Z-scores 2,000 times using 2,000 random draws of pairs. The distributions of those products for each transcript are displayed as boxplots.

#### 1.4 Inferring BioFM-eQTLs

One primary goal of BioFM scoring activities is to infer which variants have a nonzero effect on gene expression. Since the BioFM score is unlikely to take a value of exactly 0 when the true effect is 0, we need to consider the noise term $\epsilon_{i\ell}$ when making an inference. A statistical model of BioFM scores such as the one specified above in Equation 1.2 implies a true effect of the variant on expression. This can be interpreted as the effect which the model would produce if the size of the training set (individuals) were infinite, the model were perfectly specified, and the model were perfectly trained. In practice, we will have a finite training set and a model which is potentially neither perfectly specified nor trained. The standard deviation of $\epsilon_{i\ell}$, which we will refer to here as the standard error of the BioFM score, can be estimated using repeated perturbations to the BioFM input/output or via the model gradients. The number of combined perturbations which can be made to a BioFM model is very large, but the principle is to perturb the model via its input, parameters, and output, and sum the variability in BioFM scores across the three sets of perturbations. Gradient methods can approximate the BioFM score standard error by approximating it with a linear function. The degree to which this approximation is precise is not always known or high. We intend to develop inference methods which can be applied to a single checkpoint of a non-stochastic model, where the only inputs to the BioFM SE calculation are the mutant and wild type predictions in the predicted interval. As we will see, some methods of inference permit an inference of effect as well as non-effect, whereas some just provide an inference of effect. This is consistent with hypothesis testing in statistics and a posterior inference of effect size. We will describe both frameworks here.

##### 1.4.1 Hypothesis testing

Hypothesis testing of BioFM scores can be performed using the statistical model described above. The null hypothesis is that the true effect of the variant on expression is 0, and the alternative hypothesis is that the true effect is nonzero, denoted as:

$$H_{0\ell} : S^0_{i\ell} = 0 \quad \text{vs} \quad H_{1\ell} : S^0_{i\ell} \neq 0. \tag{17}$$

To reject $H_{0\ell}$ at a fixed false positive rate $\alpha$, we must know the probability distribution of the BioFM score under this null hypothesis. Even if we assume the bias $\mu_{i\ell}$ is 0 and we have a consistent estimate of $\text{Var}(\epsilon_{i\ell})$, we still cannot derive the distribution of $S_{i\ell}$ under $H_{0\ell}$ analytically if the mutant and wild type predictions across the predicted interval are spatially autocorrelated. For some BioFM scoring functions such as the mean difference function introduced in Equation 1.1, we may be tempted to assume asymptotic normality, but spatial autocorrelation can prevent such a convergence. If if empirical observations support approximate normality of an empirical set of BioFM scores, still a theoretical guarantee that the false positive rate is controlled a level $\alpha$ is lost. The degree to which the false positive rate will be deflated or inflated will not generally be known because the spatial autocorrelation magnitude and structure will not generally be known.

Figure 3 shows an empirical distribution of 1.5M FlashRNA Jung et al. [2025] scores. These results demonstrate that Gaussian, Cauchy, and Laplace distributions parameterized by maximum likelihood each do not accurately model the empirical distribution of BioFM scores. The Gaussian mixture approximation is better than the other approximations, and this approach is exactly the ‘variance decomposition’ (VCD) approach introduced in the main text. We started with 34M scores, filtered to 17M with transcript length greater than 4,166 bp and less than 5,506 bp, then to 15M non-outlying scores, and finally to a random selection of 10% of all variant-transcript pairs. Outlying scores were defined as scores greater than 5 times the median absolute deviation in absolute value. This final set contained 876 protein-coding transcripts. The restriction of plotted transcripts to a small range of transcript lengths was done to prevent variation in BioFM score magnitudes due to transcript length. Equation 1.1 demonstrated this feature of BioFM scores, and here its contribution to score magnitude is approximately constant across all transcripts. The range of allowed transcript lengths is exactly the 75th to 87.5th quantiles of transcript lengths from a larger set of 7,485 protein-coding transcripts. Transcript length was calculated as the sum of base pair positions across all exons of the transcript.

### 2 Gene-based testing

Gene-based association testing refers to the joint testing of a gene-specific set of variants for association with a phenotype. These tests can be performed using only GWAS summary statistics and variants may or may not be in linkage disequilibrium (LD). The null hypothesis is that none of the variants in the gene-specific set are associated with the phenotype. The alternative hypothesis is that at least one of the variants in the gene-specific set is associated with the phenotype. Gene-based tests will be classified here as burden-type tests or quadratic tests. The key advantage of gene-based tests is that they can increase power to detect associations by aggregating the effects of multiple variants. These tests can be more powerful than single-variant tests when the power to detect individual variants is weak. This can happen when individual variant effect sizes are small in magnitude.

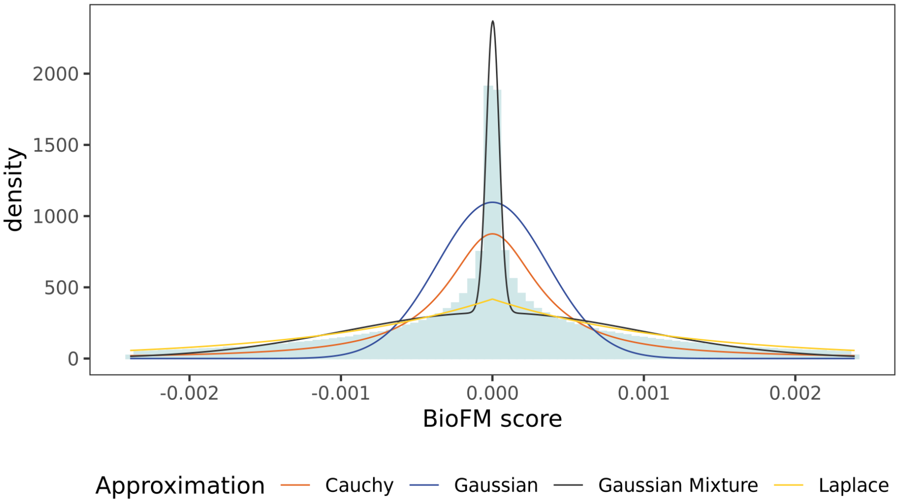

Figure 3: Histogram of FlashRNA scores sampled from 10% of all scored variants for each of 876 protein-coding transcripts in Whole Blood. The theoretical densities of Gaussian, Mixture Gaussian, Cauchy, and Laplace distributions parameterized by maximum likelihood are overlaid for comparison.

We will use the following notation in the subsections below. Let $S_i^\ell$ represent the BioFM score for the $i$th variant in a set of $N_\ell$ variants specific to the $\ell$th gene, $\mathbf{W}_\ell = \text{diag}(S_{i\ell})_{i=1}^{N_\ell}$ be the diagonal matrix of BioFM scores, and $\mathbf{K}_\ell = \text{diag}(K_{i\ell}^2)_{i=1}^{N_\ell}$ be the diagonal matrix of their variances. The assumed diagonality of this matrix was established earlier when we observed approximately no correlation between BioFM scores for neighboring variants. Let $\widehat{\boldsymbol{\beta}}_\ell = (\widehat{\beta}_{i\ell})_{i=1}^{N_\ell}$ be the vector of multivariate normal GWAS-estimated effect sizes for the same $N_\ell$ variants and $\boldsymbol{\Sigma}_\ell$ be its variance-covariance matrix. This variance-covariance matrix is proportional to LD, and $\mathbf{z}_\ell = \boldsymbol{\Sigma}_\ell^{-1/2}\widehat{\boldsymbol{\beta}}_\ell$. We will throughout assume unbiasedness of the GWAS-estimated effect sizes, i.e. $\text{E}(\widehat{\boldsymbol{\beta}}_\ell) = \boldsymbol{\beta}_\ell$.

The statistical hypotheses of a gene-based test are in general:

$$H_0^\ell : \cap_{i=1}^{N_\ell}\{\beta_{i\ell} = 0\} \quad \text{vs} \quad H_1^\ell : \cup_{i=1}^{N_\ell}\{\beta_{i\ell} \neq 0\}. \tag{18}$$

The null hypothesis $H_0^\ell$ can be tested using either a sign or unsigned test statistic, which we respectively describe as burden-type and quadratic tests. Both tests assume strictly positive weights, and the burden-type test will assume that the mean of nonzero effects is not equal to zero. Burden-type tests can be more powerful when the effects of the variants in the gene-specific set are in the same direction, while quadratic tests can be more powerful when the effects of the variants in the gene-specific set are in different directions.

#### 2.1 BioFM score-weighted quadratic tests

Key observations

1. Any weighting matrix $\mathbf{G}(\mathbf{W}_\ell; \mathbf{\Theta}_\ell)$ chosen independently of the Z-statistics and constrained to finite non-negative values preserves the test's false positive rate, so the choice of weighting scheme can be driven by power considerations alone.
2. Weighting only helps power when larger weights coincide with variants carrying larger true signals; a poorly-informative weighting can actually lose power relative to the unweighted test because it inflates the critical value faster than it inflates the expected test statistic. This implies that researchers should check the sensitivity of the critical value to the chosen weights. If the critical value is very sensitive to the weights, researchers should be very confident that the weighting scheme is appropriate.

A quadratic statistic can be defined in general as:

$$Q_\ell := \mathbf{z}_\ell^\top \mathbf{G}(\mathbf{W}_\ell; \mathbf{\Theta}_\ell)\mathbf{z}_\ell \tag{19}$$

where $\mathbf{G}$ is a generic real-valued matrix function which can transform raw BioFM scores into weights using the parameters $\mathbf{\Theta}_\ell$. So long as $\mathbf{\Theta}_\ell$ is selected independent of $\mathbf{z}_\ell$ and contains finite positive values, it will not affect the false positive or negative rates of a statistical test. One exceptionally convenient approximating null distribution of $Q_\ell$ is a moment-matched Gamma distribution. The mean and variance of $Q_\ell$ under $H_0^\ell$ are:

$$\mathrm{E}(Q_\ell \mid H_0^\ell) = \mathrm{trace}\Big[\mathbf{G}(\mathbf{W}_\ell; \mathbf{\Theta}_\ell)\mathbf{\Sigma}_\ell\Big], \tag{20}$$

$$\mathrm{Var}(Q_\ell \mid H_0^\ell) = 2 \times \mathrm{trace}\Big[\mathbf{G}(\mathbf{W}_\ell; \mathbf{\Theta}_\ell)\mathbf{\Sigma}_\ell\mathbf{G}(\mathbf{W}_\ell; \mathbf{\Theta}_\ell)\mathbf{\Sigma}_\ell\Big]. \tag{21}$$

The (shape, rate) parameters $(\xi_\ell, \psi_\ell)$ of the approximating Gamma distribution are then:

$$\psi_\ell = \frac{\mathrm{E}(Q_\ell \mid H_0^\ell)}{\mathrm{Var}(Q_\ell \mid H_0^\ell)} = \xi_\ell \times \mathrm{E}(Q_\ell \mid H_0^\ell). \tag{22}$$

It is then apparent that there is no consequence of using $\mathbf{z}_\ell$ instead of $\widehat{\boldsymbol{\beta}}_\ell$ in the definition of $Q_\ell$, since the variance-covariance matrix $\mathbf{\Sigma}_\ell$ is used to de-correlate the GWAS-estimated effect sizes. The quadratic statistic $Q_\ell$ can be used to test the null hypothesis $H_0^\ell$ by comparing it to the approximating Gamma distribution. Some options for $\mathbf{G}$ include:

- $\mathbf{G}(\mathbf{W}_\ell; \mathbf{\Theta}_\ell) = \mathbf{W}_\ell^2$, which weights GWAS Z-statistics by squared BioFM scores.
- $\mathbf{G}(\mathbf{W}_\ell; \boldsymbol{K}_\ell) = (\mathbf{W}_\ell^2 - \boldsymbol{K}_\ell)_+$, which weights GWAS Z-statistics by the squared BioFM scores above a threshold $\boldsymbol{K}_\ell$. We use the notation $(\cdot)_+$ to indicate that negative values are set to zero.
- $\mathbf{G}(\mathbf{W}_\ell; \mathbf{K}_\ell) = \mathbf{K}_\ell^{-1}\mathbf{W}_\ell^2$, which is a diagonal matrix of squared BioFM scores weighted by the inverse of their variances.
- $\mathbf{G}(\mathbf{W}_\ell; \mathbf{\Theta}_\ell) = \mathbf{\Theta}_\ell\mathbf{W}_\ell^2\mathbf{\Theta}_\ell$, which is doubly weighted by squared BioFM scores and a generic positive matrix $\mathbf{\Theta}_\ell$. In this case, $\mathbf{\Theta}_\ell$ may be a diagonal matrix of inverse MAFs, for example. Or, it may be a diagonal matrix patterned by prior weights assigned to different variant functional annotations. This weights GWAS Z-statistics accordingly.

##### 2.1.1 Power advantages of BioFM score-weighted quadratic tests

The primary motivation for incorporating BioFM scores into gene-based tests is to increase power to detect phenotypic associations with a genetic variant. A BioFM score-weighted quadratic test can be more powerful than an unweighted quadratic test when the transformed BioFM scores $\mathbf{G}(\mathbf{W}_\ell; \boldsymbol{\Theta}_\ell)$ are positively correlated with the true effect sizes $\boldsymbol{\beta}_\ell$. In other words, if the BioFM scores are informative of the true GWAS effect sizes, then weighting the estimated GWAS effect sizes by them can increase power to detect phenotypic associations. We will demonstrate this in principle and in simulation.

To see this result in principle, we can assume fixed BioFM score weights and see how changing the observed GWAS Z-statistics affects the power of the quadratic test. We only need to consider 2 genetic variants because the same principle will extend to more. We will consider the weights of $w_1 > 1$ for the first genetic variant and 1 for the second. This is because weights are only relevant in their relative magnitude, so setting the second weight to 1 simplifies the deduction. Also note that fixing the weights fixes the critical value of the test statistic. The Z-statistics $\mathbf{z} = (Z_1, Z_2)^\top$ are yet determined but obey the constraint of

$$Z_1^2 + Z_2^2 = r^2 < \infty. \tag{23}$$

Now observe the test statistic $Q$ as a function of the Z-statistics and weights:

$$Q = Z_1^2 w_1 + Z_2^2. \tag{24}$$

The power to reject $H_0$ using $Q$ is maximized by $\mathbf{z}$ when $Q$ is maximized. The maximum of $Q$ is achieved when $Z_1 = r$ and $Z_2 = 0$. This is because the weight $w_1 > 1$ and therefore the assigned contribution of $Z_1$ to $Q$ via the weights is greater than that of $Z_2$. The result can be seen by more simply using chi-squares $(Z_1^2, Z_2^2)$ and noting

$$\frac{\partial Q}{\partial Z_1^2} = w_1 - 1 > 0 \tag{25}$$

$$\frac{\partial Q}{\partial Z_2^2} = 1 - w_1 < 0. \tag{26}$$

This states that increases in $Z_1^2$ increase $Q$ more than increases in $Z_2^2$. Therefore, the power to reject $H_0$ is maximized when the GWAS Z-statistic for the first variant is maximized and that for the second variant is minimized. In other words, when variants with larger BioFM score weights also have larger Z-statistics, power of the quadratic test of phenotypic association will be larger.

To view this result in simulation, we will use a similar setup to above but now fix the mean of GWAS Z-statistics and vary the weights which we apply to them. We will still use just two variants. The data-generating distribution is:

$$(Z_1, Z_2)^\top \sim \mathcal{N}\Big([\mu_1, 0]^\top, \rho \mathbf{1}\mathbf{1}^\top + [1 - \rho]\mathbf{I}\Big), \tag{27}$$

$$\mu_1^2 \in \{0, 3, 6, 9\}, \tag{28}$$

$$\rho \in \{0.0, 0.90\}. \tag{29}$$

$$\tag{30}$$

We will consider the following weights for the two variants:

$$0 \leq w_1 \leq 5, \tag{31}$$

$$w_2 = 1. \tag{32}$$

We will use the Gamma approximation to the null distribution of $Q$ to compute power analytically, so there is no drawing from the distribution above. Let $(\xi_0, \psi_0)$ and $(\xi_1, \psi_1)$ respectively be the shape and rate parameters of the Gamma distribution under $H_0$ and $H_1$. These are calculated from quadratic forms following the schema of Equation 2.1. The power to reject $H_0$ at level $\alpha$ is approximately:

$$1 - F_\Gamma\Big(F_\Gamma^{-1}[1 - \alpha; \xi_0, \psi_0]; \xi_1, \psi_1\Big), \tag{33}$$

where $F_\Gamma(x; \xi, \psi)$ is the CDF of a Gamma distribution with shape parameter $\xi$ and rate parameter $\psi$. This is the formula we will use to compute power for this simulation. The results of this simulation are shown in Figure 4. These results demonstrate that the weighted quadratic test statistic is more powerful than the unweighted quadratic test statistic when the larger weight is applied to the variant with the larger effect size/non-centrality parameter. The power advantage is more pronounced when the two variants are in high LD ($\rho = 0.90$) than when they are not in LD ($\rho = 0.0$). Additionally, the relative power gains made by the weighted statistic diminish as the absolute power of the underlying unweighted test increases. This happens when the non-centrality parameter of the first variant is increased from 3 to 9. In this case, the unweighted test is already very powerful and there is little room for improvement by weighting the test statistic. Therefore, the most pronounced power gains may be made for variant sets with small to moderate average effect sizes.

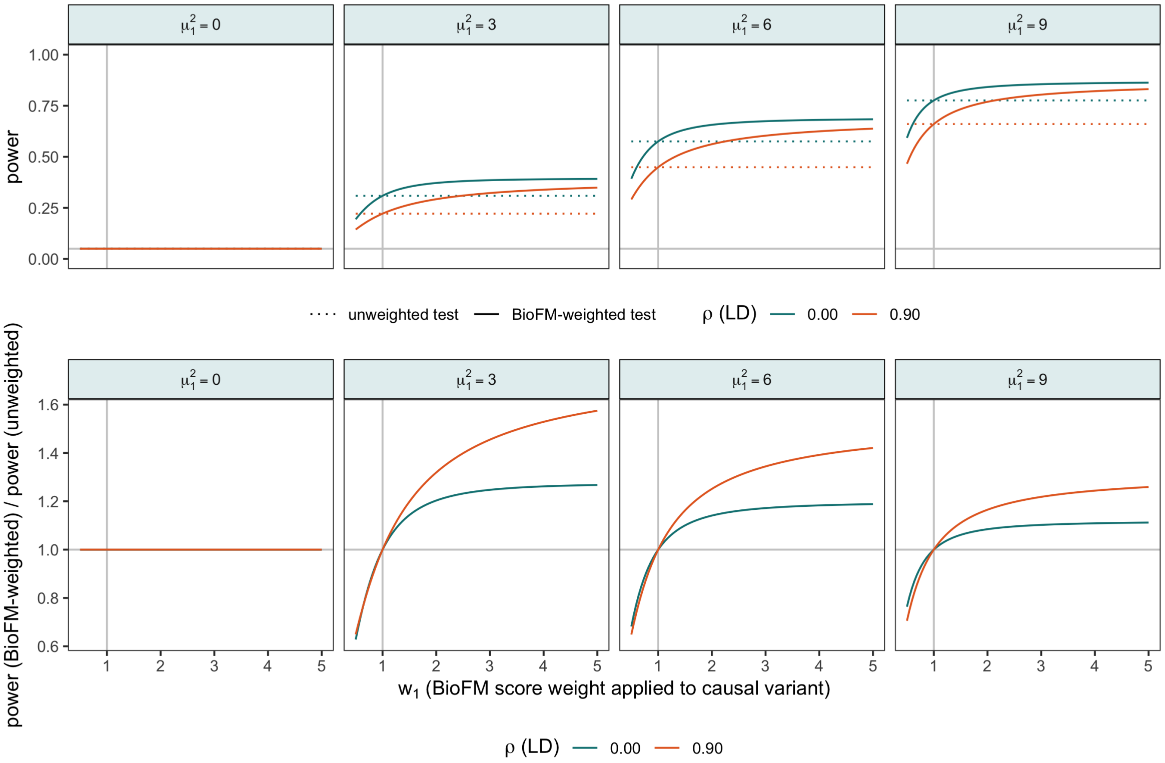

Figure 4: Power of a BioFM score-weighted quadratic test of phenotypic association with two genetic variants with weights of $w_1$ and 1, non-centrality parameters of $\mu_1^2$ and 0, and an LD correlation of $\rho$. (top) The x-axis shows the BioFM score weight $w_1$ applied to the first variant. The y-axis shows the power to reject the null hypothesis of no phenotypic association. (bottom) The x-axis shows the BioFM score weight $w_1$ applied to the first variant. The y-axis shows the ratio of power of the BioFM score-weighted quadratic test to that of an unweighted quadratic test.

When considering the power of an weighted quadratic test, it is important to consider how the critical value of the test changes as the weights change. Power can certainly be gained by a weighted quadratic test, but as we saw in Figure 4, power can also be lost if lower weights are applied to larger signals. This highlights a tradeoff between the the altered critical value and altered test statistic when weights are applied. Figure 5 shows the critical values of the weighted quadratic test as a function of the weight $w_1$. This result shows that larger weights can greatly increase the critical value of the test. If a large weight is applied to a variant with a small effect size, power may be lost because the critical value is increased greatly but the test statistic is not. So, in some applications, a weighted quadratic test may be less powerful than an unweighted quadratic test if the BioFM score weights are not informative of the true effect sizes of the variants in the set.

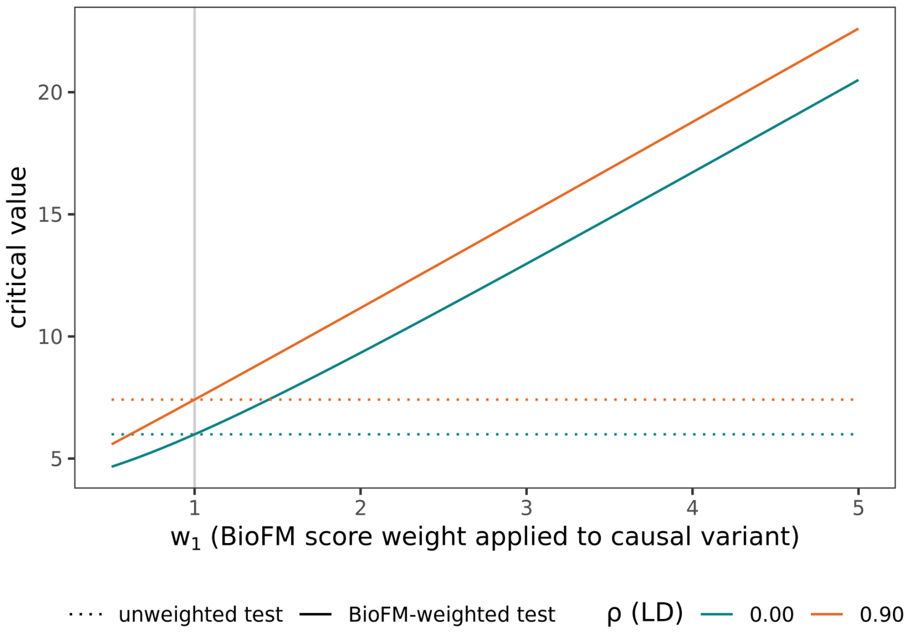

Figure 5: Critical values of unweighted and BioFM score-weighted quadratic tests of phenotypic association with two genetic variants with weights of $w_1$ and 1, non-centrality parameters of $\mu_1^s$ and 0, and an LD correlation of $\rho$. The x-axis shows the BioFM score weight $w_1$ applied to the first variant. The y-axis shows the critical value of the test.

#### 2.2 Burden-type tests

Key observations

1. A BioFM score-weighted burden test only outperforms the unweighted version when the joint MAF and BioFM score weights are concordant with the true effect sizes, i.e. larger weights land on variants with larger true effects; uninformative weights confer no benefit.
2. The power advantage is largest when the weighted variants are in high LD and when the unweighted test is only weakly powered to begin with; there is little room for improvement once the unweighted test already has high power.

If BioFM scores are correlated with true GWAS effect sizes, then a BioFM score-weighted burden-type test can be more powerful than a standard burden-type test. By ‘burden-type’ test, we refer to a test statistic which is a linear combination of BioFM score-weighted GWAS Z-statistics. Additional weighting by variant effect size is also possible, as we will see. A burden-type statistic can be defined in general for a vector of GWAS estimates $\widehat{\boldsymbol{\beta}}_\ell = (\widehat{\beta}_{i\ell})$ and diagonal BioFM score-weight matrix

$$\mathbf{W}_\ell = \text{diag}\Big[g(S_i^\ell; \theta_{i\ell})\Big]_{i=1}^{N_\ell} \tag{34}$$

as:

$$U_\ell := \sum_{i=1}^{N_\ell} g(S_i^\ell; \theta_{i\ell})\widehat{\beta}_{i\ell}, \tag{35}$$

$$= \mathbf{1}^\top \mathbf{W}_\ell \widehat{\boldsymbol{\beta}}_\ell, \tag{36}$$

where $g$ is a generic real-valued function which can transform raw BioFM scores into weights using the parameters $\theta_{i\ell}$, which may include (e.g.) the inverse of the variant's minor allele frequency (MAF). The hypotheses are:

$$H_0^\ell : \sum_{i=1}^{N_\ell} g(S_i^\ell; \theta_{i\ell})\beta_{i\ell} = 0 \quad \text{vs} \quad H_1^\ell : \sum_{i=1}^{N_\ell} g(S_i^\ell; \theta_{i\ell})\beta_{i\ell} \neq 0, \tag{37}$$

so it is important to choose $g$ such that the BioFM score weights are not all equal to zero. The mean and variance of $U_\ell$ under $H_0^\ell$ are:

$$\text{E}(U_\ell \mid H_0^\ell) = 0, \tag{38}$$

$$\text{Var}(U_\ell \mid H_0^\ell) = \mathbf{1}^\top \mathbf{W}_\ell \boldsymbol{\Sigma}_\ell \mathbf{W}_\ell \mathbf{1}, \tag{39}$$

where $\boldsymbol{\Sigma}_\ell$ is the variance-covariance matrix of the GWAS-estimated effect sizes. The burden-type statistic $U_\ell$ can be used to test the null hypothesis $H_0^\ell$ by comparing it to a normal distribution with mean and variance as above.

##### 2.2.1 Power advantages of BioFM score-weighted burden-type tests

The burden-type statistic $U_\ell$ is a weighted linear combination of GWAS-estimated effect sizes. A test of $H_0^\ell$ using $U_\ell$ is equivalent to a test using $U_\ell^2$. Let

$$\sigma_\ell^2 := \text{Var}(U_\ell \mid H_0^\ell) = \mathbf{1}^\top \mathbf{W}_\ell \boldsymbol{\Sigma}_\ell \mathbf{W}_\ell \mathbf{1}. \tag{40}$$

Then, under the null and alternative hypotheses, we have:

$$\frac{U_\ell^2}{\sigma_\ell^2} \mid H_0^\ell \sim \chi^2(1), \tag{41}$$

$$\frac{U_\ell^2}{\sigma_\ell^2} \mid H_1^\ell \sim \chi^2\left(1, \frac{\left[\mathbf{1}^\top \mathbf{W}_\ell \boldsymbol{\beta}\right]^2}{\sigma_\ell^2}\right), \tag{42}$$

where $\chi^2(a, \lambda)$ denotes a non-central chi-squared distribution with $a$ degrees of freedom and non-centrality parameter $\lambda$. We will use these two expressions to study the power of a BioFM score-weighted burden-type test. We will show that the power of a BioFM score-weighted burden-type test can be greater than that of an unweighted burden-type test when the BioFM scores are informative of the true GWAS effect sizes. Note that the non-centrality parameter of the non-central chi-squared distribution under $H_1^\ell$ can be interpreted as a ratio of the BioFM score-weighted signal to the BioFM score-weighted noise. The signal is the BioFM score-weighted sum of true GWAS effect sizes, and the noise is the BioFM score-weighted variance of the GWAS-estimated effect sizes. If the BioFM scores are informative of the true GWAS effect sizes, then the signal can be larger than that of an unweighted burden-type test, and the noise will be smaller than that of an unweighted burden-type test. This can lead to a larger non-centrality parameter and therefore greater power to reject $H_0^\ell$.

The power of the BioFM score-weighted burden-type test is defined as:

$$\text{Power}(U_\ell^2) = 1 - P\left(\frac{U_\ell^2}{\sigma_\ell^2} > Q_0 \mid H_1^\ell\right), \tag{43}$$

where $Q_0$ is the critical value of the test statistic under $H_0^\ell$ at a given significance level $\alpha = 0.05$:

$$P\left(\chi^2(1) > Q_0\right) = \alpha. \tag{44}$$

Since we have an analytical expression for the distribution of $U_\ell^2/\sigma_\ell^2$ under $H_1^\ell$, we can compute the power of the BioFM score-weighted burden-type test exactly. To demonstrate how power changes as the BioFM score weights change, we will consider a simple case of two variants in a gene-specific set. We will use the following data-generating distributions:

$$(\widehat{\beta}_1, \widehat{\beta}_2)^\top \sim \mathcal{N}\left([\beta_1, 0]^\top, \left[\rho \mathbf{1}\mathbf{1}^\top + (1 - \rho)\mathbf{I}\right] n^{-1}\right), \tag{45}$$

$$\beta_1 \in \{0, 0.005, 0.010, 0.015\}, \tag{46}$$

$$\rho \in \{0.0, 0.90\}, \tag{47}$$

$$n = 500,000. \tag{48}$$

You can regard the scale of $\beta_1$ as the square root of the ratio of SNP heritability to the total number of causal variants for the phenotype. For example, $0.2/300$. This data-generating model assumes that the first variant is causal and the second variant is non-causal. The correlation $\rho$ represents the LD between the two variants, $n$ is the GWAS sample size, and genotypes are implicitly standardized to have unit variance and mean 0. We will consider the following weights for the two variants:

$$0 \leq w_1 \leq 5, \tag{49}$$

$$w_2 = 1. \tag{50}$$

The results are displayed in Figure 6. These results demonstrate that the weighted burden-type test statistic is more powerful than the unweighted burden-type test statistic when the larger weight is applied to the variant with the larger effect size. The power advantage is more pronounced when the two variants are in high LD ($\rho = 0.90$) than when they are not in LD ($\rho = 0.0$). Additionally, the relative power gains made by the weighted statistic diminish as the absolute power of the underlying unweighted test increases. This happens when the effect size of the first variant is increased from 0.005 to 0.015. In this case, the unweighted test is already very powerful and there is less room for improvement by weighting the variant effect size estimates. Therefore, the most pronounced power gains may be made for variant sets with small to moderate average effect sizes.

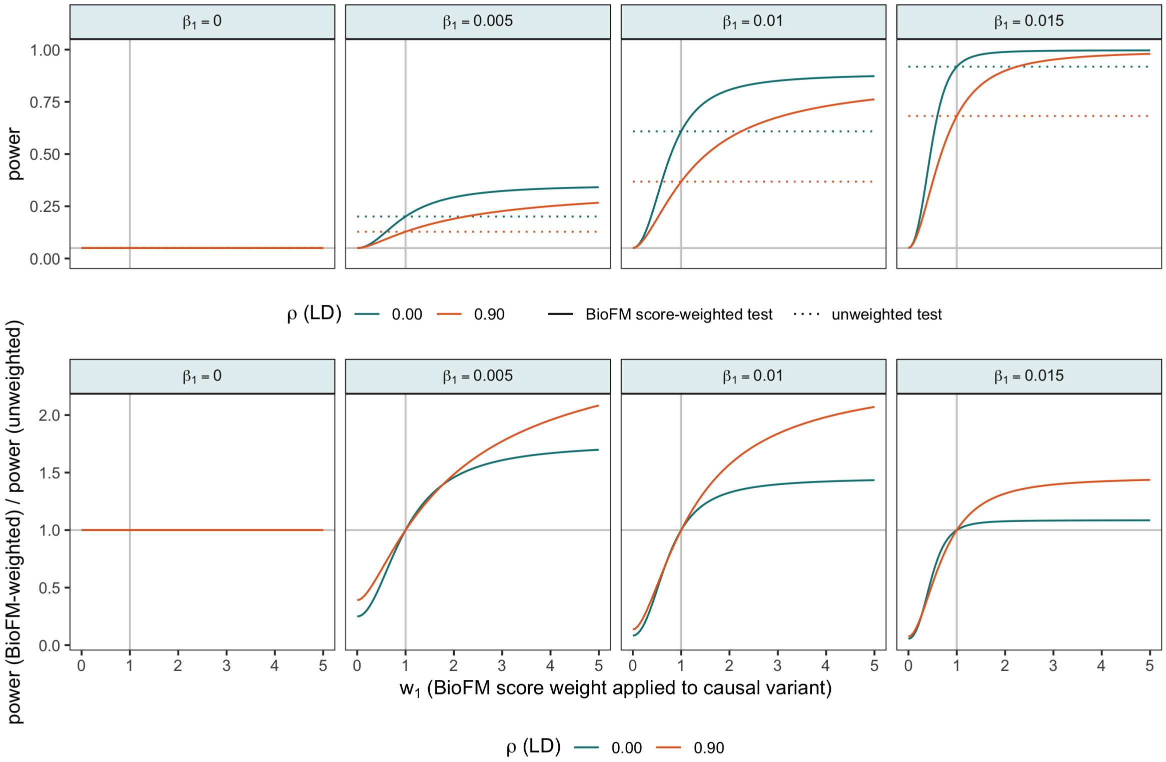

Figure 6: Power of a weighted burden-type test of phenotypic association with two genetic variants with weights of $w_1$ and 1, variant effect sizes of $\beta_1$ and 0, and an LD correlation of $\rho$. (top) The x-axis shows the BioFM score weight $w_1$ applied to the first variant. The y-axis shows the power to reject the null hypothesis of no phenotypic association. (bottom) The x-axis shows the BioFM score weight $w_1$ applied to the first variant. The y-axis shows the ratio of power of the weighted burden-type test to that of an unweighted burden-type test.

### 3 Mendelian Randomization (MR)

Key observations

1. Mendelian Randomization (MR) can be performed using BioFM scores as variant-exposure effect size estimates and standard GWAS effect size estimates under the assumption that GWAS effect sizes approximate allelic fold change (aFC) estimates. Then, the analysis is assumed to be completed on the aFC scale.
2. Adjustments for horizontal pleiotropy and weak instrument bias can be made in the standard way in BioFM-integrated MR as in conventional MR, since these methods practically account for nonzero uncertainty in variant-exposure effect size estimates and for outliers in the linear regression that MR effectively performs.

Let $\mathbf{s}_\ell = (S_{i\ell})_{i=1}^{N_\ell}$ be the $N_\ell$-length vector of BioFM scores for $N_\ell$ variants scored for the $\ell$th transcript, $\widehat{\boldsymbol{\beta}}_\ell = (\widehat{\beta}_{i\ell})_{i=1}^{N_\ell}$ be the corresponding $N_\ell$-length vector of GWAS-estimated variant effect sizes on the phenotype, and $\mathbf{\Sigma}_\ell$, $\mathbf{K}_\ell$ respectively be their variance-covariance matrices. As before, we assume that $\mathbf{K}_\ell = \text{diag}(K_{i\ell}^2)$ is diagonal and that $\mathbf{\Sigma}_\ell$ can be alternatively expressed using the LD matrix $\mathbf{R}_\ell$: $\mathbf{\Sigma}_\ell = \mathbf{D}_\ell \mathbf{R}_\ell \mathbf{D}_\ell$, where $\mathbf{D}_\ell$ is a diagonal matrix of the GWAS standard errors. In standard two-sample MR applications, correlation between $\widehat{\beta}_{i\ell}$ and $S_{i\ell}$ can only be induced if there is nonzero overlap of the study participants which were used to calculate each value. This would mean some of the same subjects present in a GWAS study were used to train the BioFM model. Since this almost certainly does not occur in practice, we will assume that $\widehat{\beta}_{i\ell}$ and $S_{i\ell}$ are independent. This assumption is important for the validity of MR causal effect estimates, since a lack of adjustment for an actually nonzero correlation between these quantities can bias causal effect estimates. Here, we will not make such an adjustment becuase in MR applications with BioFMs it is generally not necessary.

#### 3.1 Causal model

We found above in Section 1.2 that the BioFM score

$$S_{i\ell} = I_{i\ell} S^0_{i\ell} + \mu_{i\ell} + \epsilon_{i\ell} \tag{51}$$

has the following expected value and variance:

$$\mathrm{E}(S_{i\ell}) = S^0_{i\ell}(2\rho + \rho_0 - 1) + \mu_{i\ell}, \tag{52}$$

$$\mathrm{Var}(S_{i\ell}) = S^{(0)2}_{i\ell} \sigma^2_{I_{i\ell}} + K^2_{i\ell}, \tag{53}$$

where $\mu_{i\ell}$ is a bias term which is potentially nonzero and $I_{i\ell}$ direction of effect and has variance

$$\mathrm{Var}(I_{i\ell}) := \sigma^2_{I_{i\ell}} \tag{54}$$

$$= 4\rho(1 - \rho - \rho_0) + \rho_0(1 - \rho_0). \tag{55}$$

We will use the following notation for the parameters fitted in MR. Let $\theta_\ell$ represent the causal effect of a gene $\ell$'s expression on a phenotype and $\gamma_{i\ell}$ represent horizontal pleiotropy. The MR causal model is:

$$\widehat{\beta}_{i\ell} = S_{i\ell}\theta_\ell + \underbrace{\gamma_{i\ell}}_{\text{horizontal pleiotropy}} + \underbrace{(\widehat{\beta}_{i\ell} - \beta_{i\ell}) - (S_{i\ell} - S^0_{i\ell})\theta_\ell}_{\text{error term}}. \tag{56}$$

We will assume that any weights, such as inverse-variance weights, are pre-applied to $\widehat{\boldsymbol{\beta}}_\ell$ to avoid a very verbose notation. BioFM scores can be used as variant-exposure effect sizes alongside variant-outcome effect sizes from GWAS under the assumption that GWAS effect sizes approximate allelic fold change (aFC) effect sizes. This is because the aFC is a linear transformation of GWAS effect size estimates [Mohammadi et al., 2017] and BioFM scores calculated using the general form of Equation 1.1 are plug-in aFC estimates. To see this, note that log aFC estimates are differences of expression on chromosomes with differing haplotypes. The BioFM score from Equation 1.1 is intended to be the same mathematically, where observed expression is substituted for BioFM-predicted expression across the transcript.

#### 3.2 BioFM-eQTL inference and horizontal pleiotropy

BioFM-eQTL inference is exactly the inference task described in Section 3.2 above. We showed above in Subsection 1.3 that BioFM scores from two proximal variants, and corresponding to the same tissue and transcript, are not in general correlated with each other. When this lack of dependence holds, separate BioFM-eQTL inference can be performed for each variant and the set of instruments for MR formed by the ‘significant’ BioFM scores. This requires the standard error of each BioFM score, an estimator of which we discussed and provided above in Subsection 1.2.1. To adjust for horizontal pleiotropy in MR, standard horizontal pleiotropy inference and adjustment methods can be applied. MR can be viewed as performing robust regression, where the ‘robust’ component is the attempt to adjust for horizontal pleiotropy.

Both halves of this task proceed in the standard way used across AI-integrated (BioFM- or other xQTL-model-derived instrument) MR applications; nothing about using a BioFM score in place of a conventional QTL effect estimate changes how instrument selection or pleiotropy adjustment can be done. Instrument selection is a direct application of the eQTL inference machinery above: a variant is retained if its BioFM score is inferred to be significantly nonzero, exactly as a conventional MR analysis would retain a variant on the basis of a GWAS-significant exposure QTL, only the source of the exposure effect estimate has changed. Horizontal pleiotropy adjustment is likewise unaffected by the switch to a BioFM-derived exposure: since $\gamma_{i\ell}$ in the causal model of Subsection 3.1 enters additively and independently of the DoE indicator $I_{i\ell}$, any standard pleiotropy-robust MR estimator applies to a BioFM-derived instrument set exactly as it would to a conventional one; the BEE estimator used below [Lorincz-Comi et al., 2024] is one such approach. The one genuinely new complication introduced by BioFM scores is wrong DoE, $I_{i\ell} \neq 1$, which none of these standard estimators are built to detect or correct, since it flips the sign of the instrument-exposure link itself rather than adding pleiotropic noise to the outcome. We address this specifically in the subsections that follow.

#### 3.3 Standard MR causal effect estimator

Key observations

1. Even after correcting for BioFM score noise and horizontal pleiotropy, the standard (BEE) estimator remains biased by wrong DoE: its expectation scales with the net directional concordance $(2\rho + \rho_0 - 1)/(1 - \rho_0)$, and it collapses to zero — or flips sign — when correctly- and incorrectly-signed scores are equally likely.
2. This same DoE-driven bias minimizes statistical power exactly at the point where the expected estimate is zero, so a non-significant result near this crossover should not be read as strong evidence against a true causal effect.
3. Before trusting the sign or magnitude of a standard MR estimate built from BioFM scores, get an independent handle on both the null proportion $\rho_0$ and the directional concordance $\rho$ of the instrument set, since together they determine both the direction and the severity of the bias.

One candidate causal effect estimator corrects for the noise component of BioFM score stochasticity and horizontal pleiotropy, but ignores wrong DoE on the BioFM scores. This is the BEE estimator from [Lorincz-Comi et al., 2024] which performs the following linear regression of $\widehat{\beta}_{i\ell}$ on $S_{i\ell}$:

$$\widehat{\theta}_\ell = \frac{\sum_{i=1}^{N_\ell} S_{i\ell}\widehat{\beta}_{i\ell}}{\sum_{i=1}^{N_\ell} S_{i\ell}^2 - K_{i\ell}^2}, \tag{57}$$

iteratively after removing variants with relatively large residuals/horizontal pleiotropy. Using the statistical properties of BioFM scores from Section 1.2 and the true MR causal model from Subsection 3.1, we can find the probability limit of this estimator as $N_\ell \to \infty$. The full probability limit of the estimator above extremely verbose when $\gamma_j, \mu_j \neq 0$, so we will assume that $\gamma_j = \mu_j = 0$ for all $j$ to simplify the expression. This translates to the absence - or complete correction of - horizontal pleiotropy and no additive bias in the BioFM scores. The probability limit of the BEE estimator when $\gamma_j, \mu_j = 0$ is:

$$\text{plim}_{N_\ell \to \infty}\ \widehat{\theta}_\ell = \theta \frac{(2\rho + \rho_0 - 1)}{1 - \rho_0} \tag{58}$$

$$= \theta \Big[ P(I_j = 1 \mid I \neq 0) - P(I_j = -1 \mid I \neq 0) \Big]. \tag{59}$$

This expression states that the expected causal effect estimate is biased by the proportion of correctly signed BioFM scores, and importantly implies

$$P(I_j = 1) = P(I_j = -1) \implies \text{E}(\widehat{\theta}_\ell \mid \theta_\ell \neq 0) = 0. \tag{60}$$

This states that the expected causal effect estimate is actually zero when the proportion of correctly and incorrectly signed (zero or nonzero) BioFM scores is equal. In other words, if the BioFM scores are no better than random at predicting the direction of effect of a variant on expression, then the expected causal effect estimate will be zero even if there is a true nonzero causal effect of expression on the phenotype. This is an important result because it demonstrates that the expected causal effect estimate can be biased by the proportion of correctly nonzero-signed BioFM scores, and the magnitude of this bias is determined by the proportion of variants with truly no effect on expression, $\rho_0$.

This relationship is demonstrated in Figure 7 which shows that for $\rho_0 = 0$ - i.e., all variants have true nonzero effects - the mean causal estimate can flip sign if $\rho_1 < 1/2$. For $\rho_0 = 0.25$, the mean causal estimate can flip sign if $\rho_1 < 0.375$. For $\rho_0 = 0.5$, the mean causal estimate can flip sign if $\rho_1 < 0.25$. This demonstrates that the expected causal effect estimate is biased by the proportion of correctly nonzero-signed BioFM scores, and the magnitude of this bias is determined by the proportion of variants with truly no effect on expression, $\rho_0$.

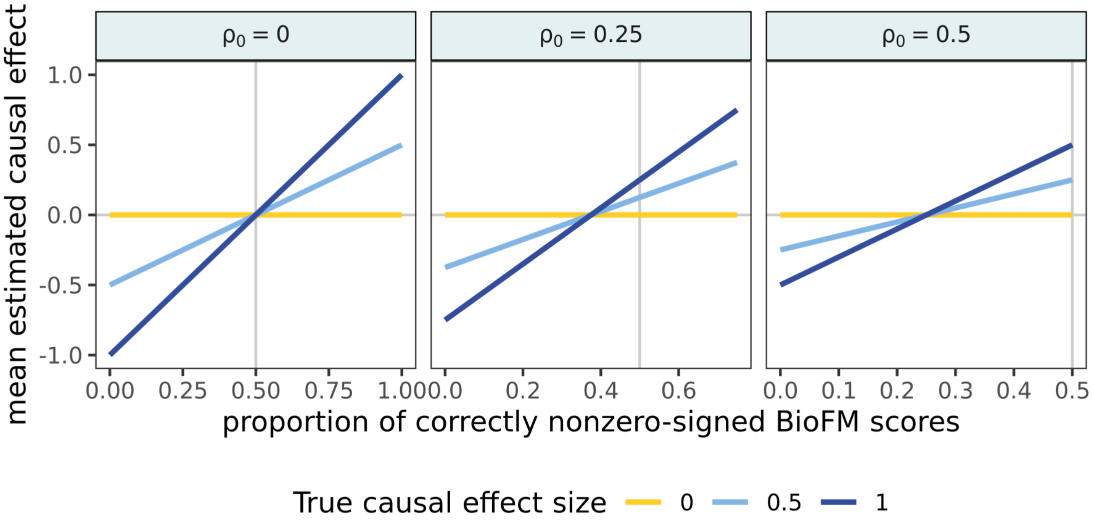

Figure 7: Bias in MR causal estimate as a function of the proportion of correctly signed BioFM scores. $\rho_0$: proportion of truly null variants. $\rho_1$: proportion of correctly signed nonzero BioFM scores.

We can also examine how this bias affects the power of a statistical test of a null causal effect by combining it with the conditional variance of the causal effect estimator, Let $\mathbf{s}_\ell = (S_{i\ell})_{i=1}^{N_\ell}$ and we have:

$$\text{Var}(\widehat{\theta}_\ell \mid \mathbf{s}_{i\ell}) = \frac{\mathbf{s}_\ell^\top \mathbf{\Sigma}_\ell \mathbf{s}_\ell}{\left(\sum_{i=1}^{N_\ell} S_{i\ell}^2 - K_{i\ell}^2\right)^2} := \tau_\ell^2. \tag{61}$$

For a level-$\alpha$ test of the null hypothesis $H_0^\ell : \theta_\ell = 0$ vs $H_1^\ell : \theta_\ell \neq 0$, the power is:

$$\text{Power}(\widehat{\theta}_\ell) = 1 - P\left(\frac{\widehat{\theta}_\ell^2}{\tau_\ell^2} > Q_0 \mid H_1^\ell\right) \tag{62}$$

$$= 1 - F_{\chi_1^2(\lambda_\ell)}(Q_0) \tag{63}$$

where $Q_0$ is the critical value of the test statistic under $H_0^\ell$ at level $\alpha$ and $\lambda_\ell$ is the non-centrality parameter of the non-central chi-squared distribution under $H_1^\ell$. Figure 8 shows the power of the MR causal effect estimate as a function of the proportion of correctly nonzero-signed BioFM scores at various levels of $\rho_0$, the proportion of truly null variants. For $\rho_0$, power is largest when either the proportion of correctly signed or incorrectly BioFM scores is large. This is because when we almost always estimate the nonzero sign of the BioFM score incorrectly, the expected causal effect estimate is has a sign opposite of the true one, but the magnitude may still be just as large. For $\rho_0 > 0$, the point at which power is minimized by the proportion of correctly nonzero-signed BioFM scores is the same point at which the expected causal effect estimate is zero. This is because when the expected causal effect estimate is zero, the non-centrality parameter of the non-central chi-squared distribution is also zero, which minimizes power. In general, the power to detect causality becomes larger as the proportion of truly null variants in the set approaches 0.

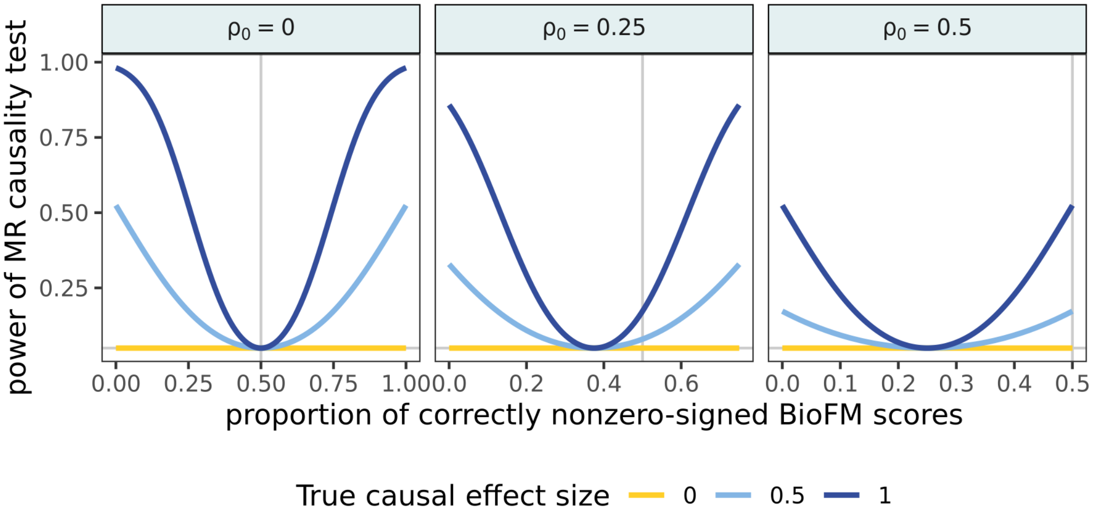

Figure 8: Power of MR causal estimate as a function of the proportion of correctly signed BioFM scores. $\rho_0$: proportion of truly null variants. $\rho_1$: proportion of correctly signed nonzero BioFM scores. The number of variants in the set is $N_\ell = 10$.

##### 3.4 DoE-corrected MR causal effect estimators

Key observations

When estimating causal effects in MR with potentially mis-signed BioFM scores, the best approach depends on which of these goals the analysis has:

- If the goal is only to **test for the presence of a causal effect** at a fixed false positive rate, bias in the point estimate is less critical, since a test can still be constructed; but be aware that DoE-driven bias in the estimator directly costs statistical power.
- If the goal is to **estimate the causal effect size accurately**, a DoE-corrected estimator is needed, and the choice among the approaches below is a bias-variance tradeoff, not a free lunch.

Four approaches may be considered when estimating causal effect sizes and/or inferring a nonzero causal effect using MR are:

- **Approach 1 (linear bias correction)** is simple to apply but can become numerically unstable, diverging to infinity as the net proportion of correctly-signed scores approaches half the truly-null proportion. Only use it when this proportion is known with confidence to be safely away from that boundary; a partial correction (scaling by $\lambda \in [q, 1]$ rather than fully to $\lambda = 1$) can reduce MSE relative to full correction.
- **Approach 2 (unsigned estimation)** sidesteps the DoE sign problem entirely by estimating $\theta_\ell^2$. Its bias-corrected version (rescaling by $1 - \rho_0$) is preferable to the uncorrected version, since it has both lower bias and lower variance.
- **Approach 3 (joint estimation of causality and DoE)** Infer BioFM score direction of effect (including null) and MR causality simultaneously using a posterior joint likelihood and Markov Chain Monte Carlo.
- **Approach 4 (Monte Carlo)** Repeatedly sample BioFM score direction of effect (including null) and estimate the MR causal effect size. Aggregate estimates across a large number of replicates to make a causal inference.

There are generally four approaches for estimating a causal effect size in MR when the BioFM scores may have the wrong sign:

- **Approach 1**: Bias-correct the MR causal effect estimate using the known proportion of correctly signed BioFM scores
- **Approach 2**: Estimate an un-signed causal effect size
- **Approach 3**: Use a posterior likelihood approach to jointly estimate the causal effect size and the proportion of correctly signed BioFM scores.
- **Approach 4**: Use a simulation-style approach to mimic the hypothesized data-generating process of BioFM scores and an imputation-style inference.

Which approach should get applied may depend on the goal(s) of the MR analysis:

- **Goal 1**: Estimate the causal effect size accurately
- **Goal 2**: Infer causality at a fixed false positive rate.

That is, sometimes researchers use MR only to infer causality, but not to precisely estimate the causal effect sign or magnitude. In this case, we only seek a reliable statistical test for the presence of a causal effect. As we saw above, bias in a causal effect estimate can affect the power of a statistical test. For example, we saw that the expected causal effect estimate can be zero even when there is a true nonzero causal effect. In this scenario, the power of the test of equality of the causal effect size would be 0 would be fixed at the Type I error/false positive rate. In other cases, researchers may want to estimate the causal effect size accurately, which requires a DoE-corrected MR causal effect estimator. When performing a bias-correction, there will inherently be lower power. This is a bias-variance tradeoff that researchers must consider when deciding which approach to use. We will discuss each of these approaches in detail below.

##### 3.4.1 Approach 1: Bias correction

From the BEE estimator above, we saw that the expected causal effect estimate is biased by the proportion of correctly nonzero-signed BioFM scores. If this proportion is known, we can correct for this bias by dividing the causal effect estimate by the proportion of correctly signed BioFM scores minus the proportion of incorrectly signed BioFM scores. This yields a DoE-corrected MR causal effect estimator:

$$\widetilde{\theta}_\ell = \widehat{\theta}_\ell \frac{1 - \rho_0}{2\rho + \rho_0 - 1}. \tag{64}$$

This is technically an unbiased estimator, but it is not necessarily an estimator that we want to apply in practice because it can approach infinity as the proportion of correctly nonzero-signed BioFM scores approaches one half of the truly null proportion. That is,

$$\widetilde{\theta}_\ell \to \infty \text{ as } 2P(I_j = 1 \mid I \neq 0) \to P(I_j = 0). \tag{65}$$

The asymptotic divergence is apparent in Figure 9 which shows the bias-corrected causal effect estimate as a function of the proportion of correctly nonzero-signed BioFM scores at fixed null score proportions. In this figure, we assume the standard MR estimate is $\widehat{\theta}_\ell = 1/3$ and we apply the bias-correction from 3.4.1. Because of this divergence, the bias-corrected causal effect estimate may be unstable in some cases. It would still be unbiased, but potentially highly imprecise. Its variance is proportional to the square of the bias-correction factor, which can be very large when the proportion of correctly nonzero-signed BioFM scores is close to one half of the truly null proportion. Note that this instability can be accounted for by transforming the bias-correction factor, but that would introduce an additional bias which would defeat the purpose of performing a bias-correction in the first place. Therefore, we recommend that researchers use this bias-corrected estimator only when the proportion of correctly nonzero-signed BioFM scores is known to be far from one half of the truly null proportion.

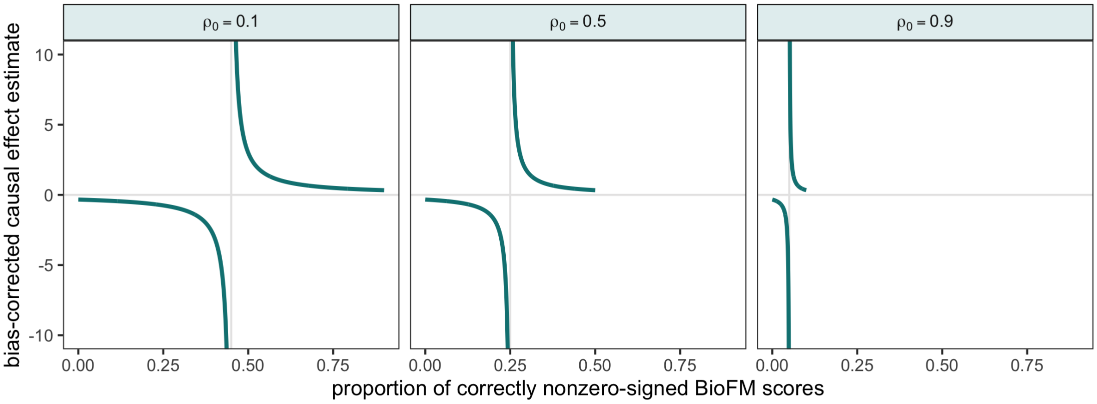

Figure 9: Bias-corrected MR causal effect estimate as a function of the proportion of correctly nonzero-signed BioFM scores at fixed null score proportions. $\rho_0$: the proportion of MR instrumental variables which truly do not affect gene expression. The standard MR estimate is $\widehat{\theta}_\ell = 1/3$ and the bias-correction is applied from Equation 3.4.1.

Consider the bias-variance tradeoff as we apply a range of bias-correction from no correction to full correction. The magnitude of correction will be controlled by $\lambda$, where:

$$\lambda \frac{1}{q} \mathrm{E}(\widehat{\theta}_\ell) = \theta\lambda, \tag{66}$$

$$q := \frac{2\rho + \rho_0 - 1}{1 - \rho_0}, \tag{67}$$

$$q \leq \lambda \leq 1. \tag{68}$$

This expression provides enough to evaluate the bias-variance tradeoff in this partially corrected causal effect estimator. These results for a hypothetical causal effect size $\theta_\ell = 1$, variance $\mathrm{Var}(\widehat{\theta}_\ell) = 0.1$, and proportions $\rho_0 = 0.3$ and $\rho = 0.6$, are displayed in Figure 10. The bias-corrected causal effect estimate is unbiased when $\lambda = 1$, but its variance is also maximized. The variance of the causal effect estimate is minimized when $\lambda = q$, but the bias is also maximized. The MSE is minimized here at a point between $\lambda = q$ and $\lambda = 1$. Therefore, there is a tradeoff between bias and variance in this bias-corrected causal effect estimator, and researchers must consider this tradeoff when deciding how much to correct for the bias in the MR causal effect estimate.

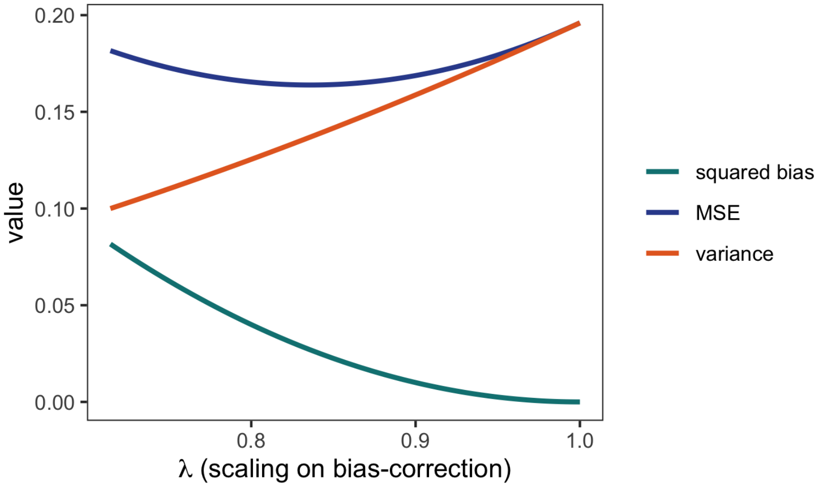

Figure 10: Bias-corrected MR causal effect estimate as a function of the proportion of correctly nonzero-signed BioFM scores at fixed null score proportions. $\rho_0$: the proportion of MR instrumental variables which truly do not affect gene expression. The standard MR estimate is $\widehat{\theta}_\ell = 1/3$ and the bias-correction is applied in a scaled way from Equation 3.4.1.

##### 3.4.2 Approach 2: Unsigned causal effect estimation

To estimate a squared causal effect size is to completely avoid the problem of DoE bias for truly causal variants. This is because the nonzero sign of the BioFM scores does not matter, as we will see. The squared causal effect size $\theta_\ell^2$ can be estimated by a mean ratio or ratio of means. That is, under the model from Section 3.1 above when $\gamma_{i\ell} = \mu_{i\ell} = 0$, we have both of the following expressions:

$$\theta^2 = \frac{1}{N_\ell} \sum_{i=1}^{N_\ell} \frac{\beta_{i\ell}^2}{S_{i\ell}^2} = \frac{\sum_{i=1}^{N_\ell} \beta_{i\ell}^2}{\sum_{i=1}^{N_\ell} S_{i\ell}^2}. \tag{69}$$

Now, to replace each element in these expressions with their corresponding estimates could lead to two causal effect estimators which perform very differently. For the first expression, the implied estimator is a mean ratio. This mean ratio may have a denominator which is very close to 0, which is an especially high risk when the proportion of null variants in the IV set $\rho_0$ is not small. In this case, an estimator based on the second expression, which is a ratio of means, may be more stable. Therefore, we will use the following unsigned causal effect estimator, again assuming for now that $\gamma_{i\ell} = \mu_{i\ell} = 0$ for all $i$:

$$\ddot{\theta}_\ell = \frac{\sum_{i=1}^{N_\ell} \widehat{\beta}_{i\ell}^2 - \sigma_{i\ell}^2}{\sum_{i=1}^{N_\ell} S_{i\ell}^2 - K_{i\ell}^2}. \tag{70}$$

The probability limit of $\ddot{\theta}_\ell$ when $\rho_0$, the proportion of null variants in the IV set, is nonzero is:

$$\text{plim}_{N_\ell \to \infty} \ddot{\theta}_\ell = \theta_\ell^2 \frac{1}{1 - \rho_0}. \tag{71}$$

Figure 11 shows the expected causal effect estimate as a function of the proportion of non-null BioFM-eQTLs for different true causal effect sizes. The expected causal effect estimate is increasingly biased away from 0 by the increasing proportions of null BioFM-eQTLs, and the magnitude of this bias is determined by the true causal effect size.

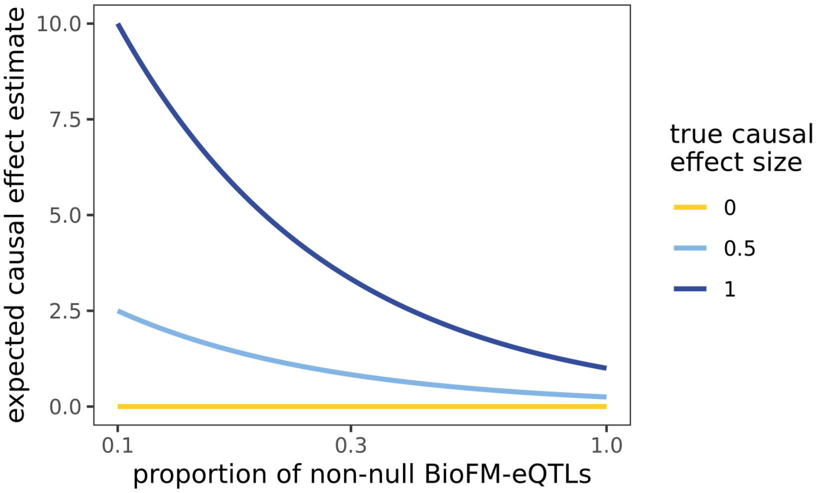

Figure 11: Expected causal effect estimate as a function of the proportion of non-null BioFM-eQTLs for different true causal effect sizes.

As before, we can consider a bias-corrected version of this estimator by multiplying it by $1 - \rho_0$:

$$(1 - \rho_0)\text{E}(\ddot{\theta}_\ell) = \theta_\ell^2. \tag{72}$$

This estimator is unbiased and does not have the same instability issue we observed with the bias-corrected BEE estimator above in Equation 3.4.1. This is because the bias-corrected estimator has expectation bounded by 0 and $\theta_\ell^2$. The bias-correction factor is always less than 1, so the variance of the bias-corrected squared causal effect estimator is always less than that of the uncorrected squared causal effect estimator. Therefore, we recommend that researchers use this bias-corrected squared causal effect estimator when they want to estimate a causal effect size in MR applications with BioFM scores because it has both smaller bias and variance than the uncorrected estimator.

##### 3.4.3 Approach 3: Joint estimation of causality and DoE

A third option treats the DoE proportions themselves as unknown parameters to be fit jointly with the causal effect, rather than external quantities that must be known (or plugged in) beforehand as in Approaches 1 and 2. This more fully reflects the three-level DoE indicator $I_{i\ell} \in \{-1, 0, 1\}$ from Section 3.1: a variant's BioFM score can be correctly signed ($I_{i\ell} = 1$, probability $\rho_\ell$), incorrectly signed ($I_{i\ell} = -1$, probability $1 - \rho_\ell - \rho_{0\ell}$), or null ($I_{i\ell} = 0$, probability $\rho_{0\ell}$). Working on the Z-score scale, $Z_{x,i\ell} = \widehat{\beta}^x_{i\ell}/\text{se}(\widehat{\beta}^x_{i\ell})$ and $Z_{y,i\ell} = \widehat{\beta}^y_{i\ell}/\text{se}(\widehat{\beta}^y_{i\ell})$, this motivates a three-component Gaussian mixture for the outcome Z-score at each variant:

$$
\begin{align}
Z_{y,i\ell} \sim\ & \rho_\ell\, \mathcal{N}\big(\alpha_\ell + Z_{x,i\ell}\theta_\ell,\ \sigma^2_\ell\big) \tag{73} \\
& + (1 - \rho_\ell - \rho_{0\ell})\, \mathcal{N}\big(\alpha_\ell - Z_{x,i\ell}\theta_\ell,\ \sigma^2_\ell\big) \tag{74} \\
& + \rho_{0\ell}\, \mathcal{N}\big(\alpha_\ell,\ \sigma^2_\ell\big), \tag{75}
\end{align}
$$

where $\alpha_\ell$ is an Egger-style intercept absorbing horizontal pleiotropy, $\sigma^2_\ell$ is residual variance, and the null component drops the $Z_x\theta$ term entirely, since a variant with $I_{i\ell} = 0$ carries no true signal through expression to transmit to the outcome. As in Approaches 1 and 2, $\rho_\ell$ and $\rho_{0\ell}$ are exactly the DoE proportions appearing in Equation 3.3 – here estimated rather than assumed – so their posteriors let us judge, after fitting, how close a given gene's instrument set sits to the bias- and power-eroding boundary identified above ($2\rho_\ell + \rho_{0\ell} - 1 \approx 0$).

Because $(\rho_\ell,\ \rho_{0\ell},\ 1 - \rho_\ell - \rho_{0\ell})$ are three proportions on a simplex, a natural joint prior is a Dirichlet distribution over the three mixture weights. This enforces the simplex constraint automatically and lets researchers encode external information – e.g., from validation of the BioFM model against experimentally-determined DoEs – as prior pseudo-counts favoring, say, a small $\rho_{0\ell}$ or a large $\rho_\ell$, while still letting the data update these proportions jointly with $\theta_\ell$. Sharper (more concentrated) Dirichlet priors pull the fitted DoE proportions toward the assumed values and behave more like a soft version of Approaches 1 and 2; flatter priors let the data determine $\rho_\ell$ and $\rho_{0\ell}$ with less external input, at the cost of needing more informative data (e.g., larger instrument sets) to identify them well.

Rather than sampling a discrete DoE indicator for each variant, marginalizing $I_{i\ell}$ out into this mixture likelihood lets $\alpha_\ell$, $\theta_\ell$, $\sigma^2_\ell$, $\rho_\ell$, and $\rho_{0\ell}$ all be fit jointly under a single posterior via Metropolis-Hastings MCMC. The posterior means of $\alpha_\ell$ and $\theta_\ell$ give the point estimate and their posterior covariance gives its uncertainty, while $\max\big(P(\theta_\ell > 0 \mid \text{data}),\, P(\theta_\ell < 0 \mid \text{data})\big)$ gives a posterior probability of direction usable for inference of causality. This flexibility comes at a cost: the approach is far more computationally expensive than Approaches 1 and 2, its results depend on the chosen priors and on convergence of the MCMC sampler, and it can fail outright for small instrument sets, in which case we fall back to an estimator such as those in Approach 1 and Approach 2. Using a Bayesian approach such as this would change the inference method, such as using credible sets rather than hypothesis testing. In the next subsection, we will discuss how to perform hypothesis testing and fine-mapping of causal genes in a locus.

##### 3.4.4 Approach 4: Simulation

Consider a fourth type of causal estimator which intends to repeatedly sample variants from the original candidate IV set based on the wrong BioFM score sign proportions. Recall from Equation 1.2 that true variant effects on expression can take three signs, and BioFM scores can incorrectly infer those signs and potentially non-negligible rates. The principle of the simulation-based approach is to repeatedly sample those signs, apply them to the observed set of BioFM scores, and make an imputation-style inference after a large number of iterations. The full proposed algorithm is presented in Algorithm 1. This shows repeated sampling of the BioFM score signs from $(-1, 0, 1)$ and updated causal estimation after each iteration. Iterations can fail when all candidate IVs have a drawn sign of 0. The set of attempted replicates is fixed at the outset, and a large number of failed replicates will intentionally inflate the variance of the causal estimate. Horizontal pleiotropy and weak instrument bias is handled within each replicate by a user-selected MR causal estimator.

**Algorithm 1** Simulation-style MR

**Require:** BioFM scores $S_{i\ell}$ and variances $K_{i\ell}^2$, GWAS effect size estimates $\widehat{\beta}_{i\ell}$ and variances $\sigma_{i\ell}^2$, MR function $\mathcal{G}_\zeta$ receiving $(S_{i\ell}, K_{i\ell}^2, \widehat{\beta}_i, \sigma_i^2)$ with parameters $\zeta$ and returning a causal estimate $\widehat{\vartheta}$ and its variance $V_\theta$, number of iterations $T$, wrong DoE proportion $\rho_0$ and correct non-zero DoE proportion $\rho$, parameters $(\upsilon, \nu)$ from a moment-matched Beta distribution using $1 - \rho - \rho_0$ as the expectation and its variance (possibly 0) as its variance, minimum number of successful simulation replicates $M_0$.

**Ensure:** Causal estimate $\widehat{\theta}$ and its variance $\tau^2$

Set iteration counter $t \leftarrow 0$, successful iteration counter $m \leftarrow 0$<br>
**while** $t < T$ **do**<br>
 $t \leftarrow t + 1$<br>
 Draw zero sign probability $\rho_0^{(t)} \sim \text{Beta}(\upsilon, \nu)$<br>
 Draw non-zero sign indicator $I_i^{(t)} \sim \text{Bernoulli}\left(1 - \rho_0^{(t)}\right)$<br>
 **if** $\sum_{i=1}^{N_\ell} I_i^{(t)} = 0$ **then**<br>
  **continue**<br>
 **end if**<br>
 $m \leftarrow m + 1$<br>
 Compute $S_{i\ell}^{(t)} \leftarrow S_{i\ell} \times I_i^{(t)}$ and $K_{i\ell}^{2(t)} \leftarrow K_{i\ell}^2 \times I_i^{(t)}$<br>
 Draw non-zero sign indicator $D_i^{(t)}$ with:<br>
 • $P\left(D_i^{(t)} = -1\right) = \left(1 - \rho_0^{(t)} - \rho\right) / \left(1 - \rho_0^{(t)}\right)$<br>
 • $P\left(D_i^{(t)} = 1\right) = \rho / \left(1 - \rho_0^{(t)}\right)$<br>
 Compute $S_{i\ell}^{(t)} \leftarrow S_{i\ell}^{(t)} \times D_i^{(t)}$<br>
 Compute $\widehat{\theta}^{(m)}, \tau^{2(m)} \leftarrow \mathcal{G}_\zeta\left(S_{i\ell}^{(t)}, K_{i\ell}^{2(t)}, \widehat{\beta}_{i\ell}, \sigma_{i\ell}^2\right)$<br>
**end while**<br>
**if** $m < M_0$ **then**<br>
 **break**<br>
**end if**<br>
Compute pooled causal estimate:

$$\widehat{\theta} \leftarrow \frac{1}{m} \sum_{j=1}^{m} \widehat{\theta}^{(j)}$$

Compute imputation-style variance:

$$\tau^2 \leftarrow \frac{1}{m} \sum_{j=1}^{m} \tau^{2(j)} + \left(1 + \frac{1}{m}\right) \frac{1}{m-1} \sum_{j=1}^{m} \left(\widehat{\theta}^{(j)} - \widehat{\theta}\right)^2$$

**return** $\widehat{\theta}$, $\tau^2$
